# Do whole-slide foundation-model embeddings improve clinicopathologic prognostic models in head and neck cancer?

**DOI:** 10.64898/2026.12.13.26370346

**Authors:** Farshad Jafarpour, Andre Dekker, Paolo Zaffino, Leonard Wee, Markus Eckstein, Maria Francesca Spadea

## Abstract

**Purpose:** Studies report that whole-slide images (WSI) improve prognostic models in head and neck squamous cell carcinoma over staging-based models. We tested whether WSI foundation-model embeddings add prognostic value for cancer-specific survival (CSS) and recurrence to routine clinical variables and pathology-report fields.

**Methods:** In the HANCOCK cohort (763 surgical patients; 124 CSS events, 175 recurrences; 611 training, 152 test), we fitted penalized Cox models from 25 clinical and pathology-report variables (Clin+Path model), with and without UNI foundation-model embeddings averaged over each lymph-node or primary-tumor slide. We measured the change in concordance index (**Δ*c***) in test patients, with paired-bootstrap 95% CIs. We repeated each fit on three random training samples, counting added value if at least two CIs lay above zero. We set this rule and the Clin+Path model’s features and penalty post hoc. We also compared the Clin+Path model with a staging-only model of pathological tumor (T) and node (N) categories.

**Results:** Values are means of three fits, and ranges span their 95% CIs. The Clin+Path model’s concordance index was 0.771 (0.684 to 0.839) for CSS and 0.720 (0.609 to 0.818) for recurrence. For CSS, the Clin+Path model exceeded the staging-only model by **Δ*c* = +0.119** (**+0.002** to **+0.260**). No WSI comparison had its CI above zero in more than one fit. The largest mean gain was **+0.048** (***−*0.037** to **+0.164**; 14 test events; minimum detectable effect, 0.107), from lymph-node slides on CSS.

**Conclusion:** In HANCOCK, averaged UNI embeddings added no detectable value to the Clin+Path model. For CSS, the Clin+Path model discriminated better than the staging-only model. Claims of added value from WSI should be tested against pathology-report fields with paired tests.

## 1 Introduction

Foundation models trained on large histopathology corpora now produce general-purpose whole-slide image (WSI) representations in the form of embeddings, lists of numbers that summarize patterns in the image [1–4]. Recent prognostic models in oncology use WSI features, including foundation-model embeddings, alone or combined with clinical variables or other data [5–13]. Reported gains are hard to interpret, because overestimated performance is a known concern in medical machine learning [14, 15]. Gains of adding embeddings from complex models, such as foundation models, should be compared to prognostic models based solely on clinical data, such as demographic, staging and other variables readily available in clinical practice.

In head and neck cancer, clinical prognostic models had a concordance index of 0.54 to 0.721 in test or validation patients across five studies (Supplementary Table S7) [16– 20]. On this scale, 1.00 indicates a perfect model and 0.50 is a model not performing better than random.

A systematic review of multimodal pathology–omics survival models found that gains over unimodal models were often small, rated all 48 studies at high or unclear risk of bias, and recommended meaningful comparison with clinical standards [21]. When any multimodal model performs better than a clinical model, it is not clear whether the gain reflects routine pathology information that was omitted from the clinical data, such as findings recorded in the pathology report, or information in the images that routine pathology does not capture.

Head and neck squamous cell carcinoma (HNSCC) [22, 23] is a useful setting for testing this distinction. After primary surgery, the pathology report is the document that guides adjuvant treatment: extranodal extension and involved margins define the high-risk findings for which postoperative chemoradiotherapy is indicated [24–26]. Template-based (synoptic) pathology reporting, with one field per finding, reliably captures the most pertinent data elements [27, 28]: nodal category, extranodal extension, perineural and lymphovascular invasion, margins, grade, and tumor site. The problem is that published head and neck models compare WSI features with clinical variables, or adjust for clinical variables, that leave out most of the pathology report [16–20, 29–36]. Of the 13 such studies in Supplementary Table S7, none named extranodal extension in its main text and only one tested perineural and lymphovascular invasion [32]. Hence, it is unknown whether WSI embeddings add prognostic value to a model that uses the pathology-report fields.

We hypothesize that routine clinical variables and the pathology-report fields already hold most of the prognostic information in WSI embeddings, and more prognostic information than pathological tumor (T) and node (N) categories alone. If so, a model built on these data should gain no detectable prognostic value from WSI embeddings and should discriminate better than a model limited to T and N categories. The aim of this study is to test, in the public HANCOCK cohort of 763 surgically treated patients [37], whether WSI embeddings add prognostic value for cancer-specific survival and time to recurrence to a model built on routine clinical variables and the pathology-report fields (Clin+Path model), and how much the Clin+Path model adds over T and N categories alone for cancer-specific survival.

## 2 Methods

### 2.1 Cohort and Endpoints

HANCOCK is a public, single-center dataset of 763 patients with head and neck cancer (741 recorded as squamous cell carcinoma, 20 with no type recorded, 2 with another type) treated with primary surgery, with clinical, pathology, slide and blood data [37]. Cancer-specific survival runs from diagnosis and counts death from the cancer as the event and censors death from other causes [38]. A competing-risks (Fine–Gray) analysis [39] is in Supplementary Note S3. The models are applied after surgery, performed a median of 25 days (interquartile range, 14 to 36) after diagnosis. Time to recurrence (hereafter recurrence) runs from first treatment to the first locoregional recurrence, progression, or distant metastasis. Unlike recurrence-free survival, it censors all deaths, including cancer deaths. We left out 10 patients whose first such event was recorded before their first treatment (Supplementary Note S17). Cancer-specific survival has 124 events (16% of 763 patients, including 9 deaths of unknown cause) and recurrence 175 (23% of the remaining 753 patients). The 152 test patients (148 for recurrence) have 25 and 35 of these events, respectively. Supplementary Table S8 describes the patients. We added time to recurrence after the cancer-specific analysis. Supplementary Note S15 gives the reason and the cause-of-death coding.

### 2.2 Model Inputs

The Clin+Path model combines routine clinical variables (Clin) with the pathology-report fields (Path) of the resected specimen that HANCOCK provides as structured data. The model uses 25 variables (8 clinical, 17 pathological; Supplementary Table S3). The pathological variables include T and N category, extranodal extension (recorded as perinodal invasion [28]), lymphovascular and perineural invasion [40, 41], resection margins (R classification [42]), grade, human papillomavirus (HPV)/p16 status (tested in oropharyngeal cancer [43]), lymph-node counts and tumor site; the clinical variables include age, sex, smoking status and days from diagnosis to first treatment. Adjuvant treatment is not a model variable. Supplementary Note S7 gives the encoding of these variables into 100 or 101 features, the handling of values not assessed and the TNM editions.

HANCOCK provides embeddings of its whole-slide images from the UNI foundation model [1]. UNI is a deep-learning model trained without labels on over 100 million tiles (small squares of tissue) from over 100,000 slides. HANCOCK’s authors cut the tissue on each slide into tiles of 2,048 by 2,048 pixels, and UNI turned each tile into an embedding of 1,024 numbers (Supplementary Note S15). We averaged these embeddings into one embedding per slide (mean pooling), which needs no training on the outcome. Lymph-node slides were available for 369 patients and primary-tumor slides for 701.

All model comparisons used HANCOCK’s in-distribution split of 611 training and 152 test patients, which its authors drew to keep the cohort’s proportions of recurrences and deaths [37]. Models were fitted on training patients and scored on test patients. The main penalized Cox analyses used three random seeds (42, 7, 123; Supplementary Note S15) to show how much results vary between fits. Each seed drew a different 85% of the training set for fitting.

### 2.3 Survival Model

The main survival models were Cox proportional-hazards models with an L2 (ridge) penalty, fitted with the lifelines Python package [44]. We measured discrimination with Harrell’s concordance index (*c*) [45]. Supplementary Notes S4 and S15 give the reasons for a penalized linear model rather than a deep neural network, and Notes S3 and S10 test proportional hazards. We fitted the Clin+Path model with a fixed penalty of 1, for cancer-specific survival and for recurrence, in all patients (Supplementary Note S15). We set its features and this penalty post hoc (Supplementary Note S12). To mimic the comparison models of published multimodal studies, we also fitted a staging-only model for cancer-specific survival (T and N category alone, then with age and sex; same fixed penalty and same patients as the Clin+Path model).

### 2.4 Criterion for Added Prognostic Value

We tested two additions to the Clin+Path model, hereafter the modalities: lymph-node WSI and primary-tumor WSI. For each modality we compared the Clin+Path model with a model that adds the modality’s features. Both models were fitted and tested on the same patients, those with the modality available. Supplementary Note S13 gives the same comparison for blood biomarkers. Each WSI embedding was reduced to its first 16 principal components (Supplementary Note S15). In these comparisons, each model chose its penalty (0.1, 0.5, 1, 2 or 5) by fivefold cross-validation in the training patients. Of the 369 patients with a lymph-node slide, 365 are node-positive, because a lymph-node slide exists almost only where a resected node was positive, a selection effect [46] (Supplementary Table S8). Supplementary Note S16 gives the WSI comparisons by nodal stage and, for cancer-specific survival, in the 323 patients with both slide types.

We judged added value by the change in concordance index of the more extensive model, Δ*c*. A comparison met this criterion if the 95% confidence interval (CI) of Δ*c* lay above zero in at least two of the three seeds. We set this rule post hoc and did not register it (Supplementary Note S8). We computed each 95% CI with a paired bootstrap, which scores each comparison’s models on the same resampled patients [47]. A 95% CI above zero rejects the null hypothesis of no gain at the one-sided 2.5% level. If each 95% CI has correct coverage, our rule’s false-positive rate is at most 3.75% (Supplementary Note S8). We did not adjust for multiple comparisons. We compared the staging-only model with the Clin+Path model by Δ*c*, the same bootstrap and the same rule. We also report, without a threshold, the concordance index of a Cox model using the modality alone and the *R*^2^ of martingale residuals [48] (observed minus expected events). The concordance index of the modality alone shows whether the embeddings carry prognostic information. *R*^2^ is the share of the variance of the Clin+Path model’s residuals that the additional modality (lymph-node WSI or primary-tumor WSI) predicts in patients not used for training (Supplementary Notes S1, S2 and S8). An *R*^2^ below zero means that the modality predicts the residuals worse than their mean does.

The range given for Δ*c* spans the three seeds’ 95% CIs, from the lowest lower bound to the highest upper bound.

Our first analysis compressed the Clin+Path features to 16 principal components in the model with the added modality and used a fixed penalty of 1 in the Clin+Path model. We made the present design our main analysis post hoc, after running both designs, because in it the two models differ only in the added components and in their chosen penalty (Supplementary Note S12).

### 2.5 Statistical Power

We report the minimum detectable effect: the smallest change in concordance index the study could detect at 80% power. It was computed after the analysis (Supplementary Note S9). For cancer-specific survival, the minimum detectable effect was 0.080 in all 152 test patients, 0.082 for primary-tumor WSI and 0.107 for lymph-node WSI. For recurrence, it was 0.102 in the 148 test patients of the recurrence analysis.

### 2.6 Ethics

This study is a secondary analysis of HANCOCK [37], a de-identified public dataset. We collected no new data, so institutional review board approval and informed consent were not required.

### 2.7 Reporting

The study is reported according to the TRIPOD+AI statement [49] (checklist: Supplementary Table S6).

## 3 Results

### 3.1 Clin+Path Model Performance

The Clin+Path model had *c* = 0.771 for cancer-specific survival and *c* = 0.720 for recurrence. The three seeds’ 95% CIs together spanned 0.684 to 0.839 for cancer-specific survival and 0.609 to 0.818 for recurrence.

### 3.1 Added Prognostic Value

In each WSI comparison in Table 1, at most one seed’s 95% CI for Δ*c* lay above zero (Fig. 1). For cancer-specific survival, the mean Δ*c* was +0.015 (− 0.009 to +0.041) for primary-tumor WSI and +0.048 (− 0.037 to +0.164; 73 test patients, 14 events) for lymph-node WSI. For recurrence, the mean Δ*c* was +0.002 (− 0.067 to +0.045) for primary-tumor WSI and +0.010 (− 0.016 to +0.043) for lymph-node WSI. Alone, the embeddings had mean concordance indexes of 0.651 to 0.688, except 0.548 for primary-tumor WSI on recurrence (Table 1). In the other three comparisons, every seed’s 95% CI for the modality alone lay above 0.50, except seed 7 for lymph-node WSI on cancer-specific survival (0.443 to 0.780; Supplementary Note S8). The model with the added modality chose the largest penalty we tried in 9 of 12 WSI fits.

**Table 1.** WSI embeddings added no detectable prognostic value to the Clin+Path model, and the Clin+Path model’s concordance index for cancer-specific survival was higher than the staging-only model’s. Abbreviations: *c*, concordance index; CI, confidence interval; Clin+Path model, routine clinical variables and pathology-report fields; Δ*c*, change in *c* of the more extensive model; *R*^2^, coefficient of determination for the Clin+Path model’s martingale residuals predicted from the modality; seed, one of three repeated fits; WSI, whole-slide images; —, not applicable.

| Comparison | Patients / test patients / test events | Mean *c*, modality alone | Mean *c*, less extensive model | Mean *c*, more extensive model | Mean Δ*c* | Range of the three seeds’ Δ*c* 95% CIs | Mean *R*<sup>2</sup> | Seeds with Δ*c* 95% CI above zero |
|---|---|---|---|---|---|---|---|---|
| **Cancer-specific survival: WSI added to the Clin+Path model** |  |  |  |  |  |  |  |  |
| Primary-tumor WSI | 701 / 146 / 24 | 0.672 | 0.736 | 0.751 | +0.015 | −0.009 to +0.041 | +0.034 | 1 of 3 |
| Lymph-node WSI | 369 / 73 / 14 | 0.651 | 0.697 | 0.745 | +0.048 | −0.037 to +0.164 | −0.012 | 1 of 3 |
| **Recurrence: WSI added to the Clin+Path model** |  |  |  |  |  |  |  |  |
| Primary-tumor WSI | 692 / 142 / 33 | 0.548 | 0.743 | 0.745 | +0.002 | −0.067 to +0.045 | −0.031 | 0 of 3 |
| Lymph-node WSI | 362 / 71 / 17 | 0.688 | 0.736 | 0.746 | +0.010 | −0.016 to +0.043 | +0.080 | 0 of 3 |
| **Cancer-specific survival: Clin+Path model compared with the staging-only model** |  |  |  |  |  |  |  |  |
| All patients | 763 / 152 / 25 | — | 0.652 | 0.771 | +0.119 | +0.002 to +0.260 | — | 3 of 3 |

**Fig. 1.**
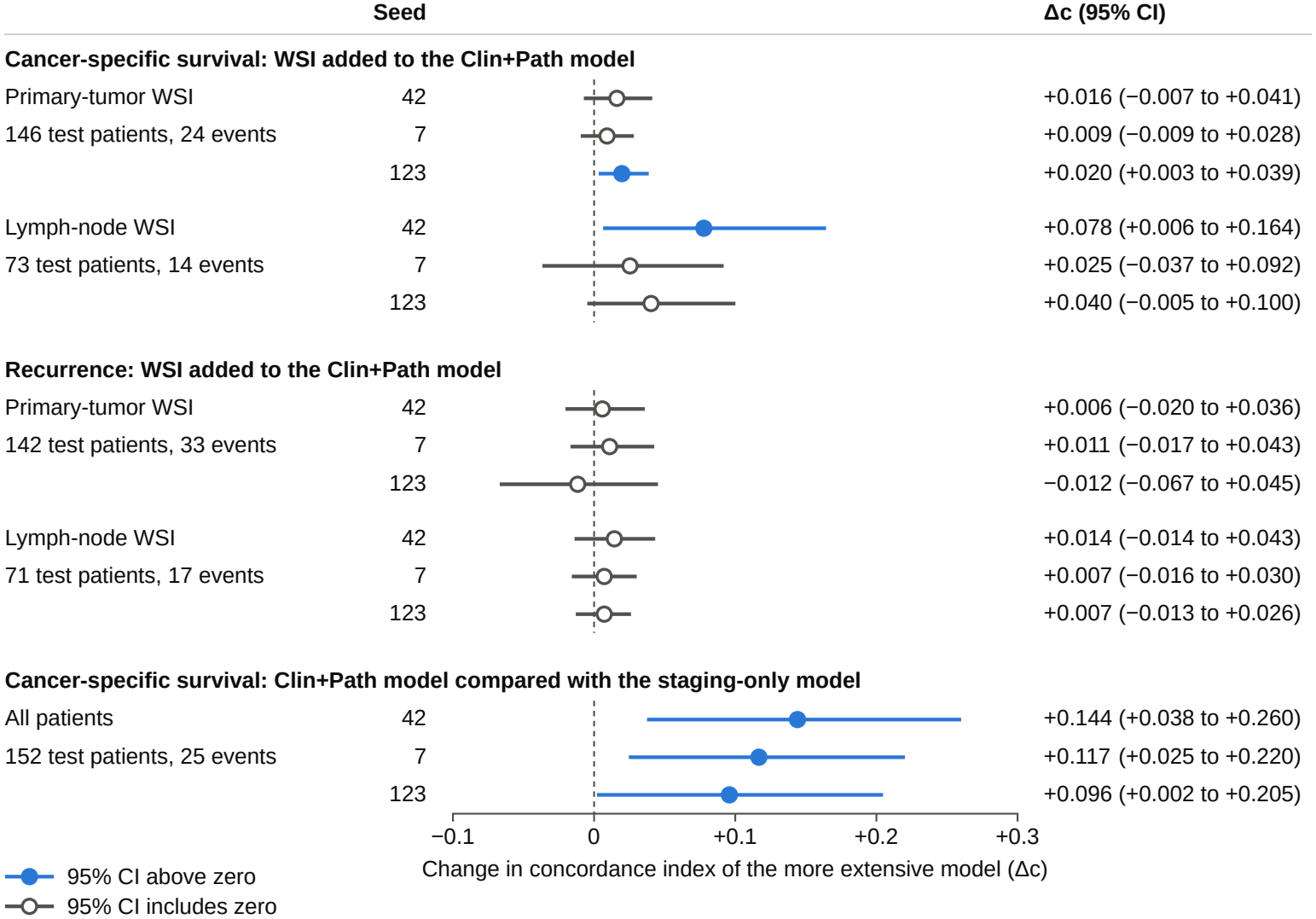
No WSI comparison had its 95% CI for Δ*c* above zero in more than one of three seeds; the Clin+Path model’s gain over the staging-only model did in all three. Filled marker, 95% CI above zero; open marker, 95% CI includes zero; dashed line, no change. Abbreviations: CI, confidence interval; Δ*c*, change in concordance index of the more extensive model; WSI, whole-slide images.

### 3.2 Staging-Only Model

The staging-only model had a cancer-specific concordance index of 0.652, against 0.771 for the Clin+Path model: Δ*c* = +0.119 (per seed +0.096 to +0.144), above the minimum detectable effect (0.080) in every seed. The 95% CIs lay above zero in all three seeds (+0.002 to +0.260; Table 1, Fig. 1). Adding age and sex to the staging-only model gave *c* = 0.647. Against staging, age and sex, the Clin+Path model’s mean Δ*c* was +0.124 (−0.003 to +0.268), with 95% CIs above zero in two of three seeds.

## 4 Discussion

We tested whether WSI foundation-model embeddings add prognostic value to a model of routine clinical variables and the pathology-report fields. In HANCOCK, mean-pooled embeddings added no detectable value. In all test patients with each slide type, at most one seed’s 95% CI of Δ*c* lay above zero, in either design, where our criterion needed two (Supplementary Note S12).

In three of the four WSI comparisons of the main analysis, the 95% CIs included gains up to +0.045. For lymph-node WSI on cancer-specific survival, the 95% CIs included gains up to +0.164, above the minimum detectable effect of 0.107 (14 test events; Supplementary Note S9). The results of the WSI comparisons are compatible with our hypothesis but do not demonstrate it.

For cancer-specific survival, the Clin+Path model’s concordance index was higher than the staging-only model’s: 0.771 against 0.652 (mean Δ*c* +0.119; 95% CIs +0.002 to +0.260). In a post hoc analysis, adding the pathology-report fields to the clinical variables gave a mean Δ*c* of +0.108 (95% CIs − 0.020 to +0.243), and adding the clinical variables to the pathology-report fields gave +0.044 (− 0.017 to +0.130; Supplementary Note S18). In both comparisons, every seed’s 95% CI included zero, so we cannot divide this gain between them. Our hypothesis predicts this gain and the results of the WSI comparisons. Alone, the embeddings had mean concordance indexes of 0.651 to 0.688 in three of the four WSI comparisons (Table 1), so they carry prognostic information, yet adding them gave no detectable gain over the Clin+Path model. We think images and some report fields overlap. In breast cancer, a model predicted a gene-expression recurrence score. With WSI in the model, grade, age and tumor size added no information, and hormone receptors still contributed [13].

Published head and neck models reported gains from WSI that we did not find. We think one reason is that their comparison models held fewer report fields than our Clin+Path model. Our staging-only model, at 0.652, lies in the range of the published clinical models (0.54 to 0.721; Supplementary Table S7) [16–20], and our Clin+Path model, at 0.771, lies above it. Nasopharyngeal models that reported gains [16, 17] also added magnetic resonance imaging, and those patients have a biopsy, not a resection report. In omics research, the added value of new data can be overestimated when clinical variables are not fully incorporated [50]. In this study, we did not re-analyze these cohorts or add WSI to our staging-only model, so we have not tested this explanation. Two studies found gains even though their comparison models held some report fields. In early tongue cancer, adding WSI features to pT and depth of invasion raised the area under the receiver operating characteristic curve (AUC) for lymph-node recurrence from 0.835 to 0.991, in 39 test patients with 7 recurrences [32]. In prostate cancer, adding image features from tissue microarrays to CAPRA-S, a score that holds margins and extracapsular extension, raised the concordance index from 0.68 to 0.73 for biochemical recurrence and from 0.80 to 0.83 for overall survival in cross-validation [51].

In HANCOCK, Dörrich et al reported an AUC of up to 0.79 for survival and recurrence status from clinical, pathology, blood, diagnosis-code and tissue-microarray features, and, for survival status, 0.65 from WSI alone and 0.69 from WSI with tissue microarrays [37]. They did not combine slides with the clinical and pathology features, which is the comparison we made.

We recommend that a claim of added value from WSI be judged against a model that holds the pathology-report fields, because what matters is the added value over readily accessible predictors [52]. We also recommend a paired test of the difference in concordance index, because in simulations censoring biased a single concordance index but not the difference between two concordance indexes on the same patients [47].

### Strengths and Limitations

Our comparison model holds all 17 pathology-report fields that HANCOCK records, the models in each comparison are scored on the same patients, and the data are public. In the main analysis, the Clin+Path features enter in full, as recommended for judging added value [50, 53], and one penalty covers them and the added components. That penalty was the largest we tried in 9 of the 12 WSI fits, so it may hide a small gain. We chose the Clin+Path model’s setup (all features, penalty of 1) after comparing it with another setup in the same test patients (Supplementary Note S12), so its concordance index and its gain over the staging-only model may be optimistic.

We set the decision rule post hoc and did not register it. Under all four combinations of our two designs and two rules (at least two of three seeds, or all three), the staging-only comparison meets the criterion in all test patients and no WSI comparison does. In the subgroups of Supplementary Note S16, WSI comparisons met the criterion only in our first analysis with the rule of two of three seeds: for cancer-specific survival, lymph-node WSI in the 323 patients with both slide types (13 test events) and primary-tumor WSI in node-negative test patients (5 events).

In the main analysis, our lymph-node comparisons had 73 and 71 test patients, and the risk scores with and without lymph-node WSI correlated at 0.974 to 0.984 (Supplementary Note S9). In small samples with such correlation, the paired bootstrap can give 95% CIs that are too wide [47].

The cohort comes from one center and is retrospective, and we did not validate the models in an external cohort. The three seeds share one test set, so they show how much a result depends on the training patients, not on the test patients. Lymph-node slides exist almost only for node-positive patients, and the lymph-node comparisons had 14 and 17 test events, so we cannot say whether lymph-node WSI adds value. Models with the Clin+Path variables had a concordance index of 0.615 in the oropharynx, with 95% CIs that include 0.50, against 0.833 outside it (Supplementary Note S11). Seventh-edition TNM staging discriminated poorly in HPV-positive oropharyngeal cancer [54]. We did not test WSI by tumor site or by HPV/p16 status.

We tested one foundation model, UNI, with mean pooling, which can dilute a small informative region that a spatially resolved or task-tuned model could capture. Each WSI comparison used one slide per patient (Supplementary Note S15), whereas a pathology report draws on every block of the specimen and on ancillary tests, so a recorded finding, such as lymphovascular or perineural invasion, may not be on the slide. We reduced each embedding to 16 principal components, which kept 64% to 70% of its variance, and did not test the rest (Supplementary Note S15). HANCOCK’s tiles were two to four times wider than most of UNI’s training tiles (Supplementary Note S15). Supplementary Note S6 reports one run with attention-based pooling [55]. HANCOCK’s report fields do not record the immune infiltrate, which an embedding could capture. We did not assess calibration (whether predicted risks match observed risks), because we compared models by discrimination and release no model for clinical use. Report fields vary between pathologists, so an embedding could be more reproducible across centers, which one cohort cannot test (Supplementary Note S14).

### Clinical Use and Next Steps

These results do not support adding mean-pooled UNI embeddings, as 16 principal components in a penalized Cox model, to prognostic models for HNSCC treated with primary surgery when the pathology-report fields are available. The results do not apply where no resection report exists, such as radiotherapy after biopsy.

The next step is an external cohort with HANCOCK’s 17 pathology-report fields, lymph-node slides and more events, with the Clin+Path model’s risk score held fixed so that only the modality is penalized. By the formula in Supplementary Note S9, detecting a gain of 0.05 would need 65 events. Authors of new models should state which report fields their comparison model holds.

## Data Availability

The dataset analyzed in this study is publicly available. We downloaded HANCOCK from its project website at Friedrich-Alexander-Universitaet Erlangen-Nuernberg (https://hancock.research.fau.eu/). It is also distributed through The Cancer Imaging Archive (https://www.cancerimagingarchive.net/collection/hancock/). The analysis code and exact package versions required to reproduce all results are publicly available in a GitHub repository (https://github.com/Farjp/hancock-wsi-embeddings-prognosis) and will be archived with a permanent DOI.

https://www.cancerimagingarchive.net/collection/hancock/

https://github.com/Farjp/hancock-wsi-embeddings-prognosis

## Competing interests

The authors declare no competing interests.

## Funding

This research received no specific grant from any funding agency in the public, commercial, or not-for-profit sectors.

## Data availability

The dataset analyzed in this study is publicly available. We downloaded HANCOCK from its project website at Friedrich-Alexander-Universität Erlangen-Nürnberg (https://hancock.research.fau.eu/) [37]. It is also distributed through The Cancer Imaging Archive [56] (https://www.cancerimagingarchive.net/collection/hancock/). The analysis code and exact package versions required to reproduce all results are publicly available in a GitHub repository (https://github.com/Farjp/hancock-wsi-embeddings-prognosis) and will be archived with a permanent DOI.

## Author contributions

**Conception and design:** Farshad Jafarpour, Andre Dekker

**Collection and assembly of data:** Farshad Jafarpour

**Data analysis and interpretation:** Farshad Jafarpour

**Manuscript writing:** All authors

**Final approval of manuscript:** All authors

**Accountable for all aspects of the work:** All authors

## Acknowledgments

We used large language models to assist with coding, debugging, and manuscript editing. All code and content were reviewed and verified by the authors, who take full responsibility for the final work.

## Notes

### Competing Interest Statement

The authors have declared no competing interest.

### Author Declarations

The study used ONLY openly available human data that were originally located at: https://hancock.research.fau.eu/ (the HANCOCK dataset, Friedrich-Alexander-Universitaet Erlangen-Nuernberg, Germany). The data were openly available before this study began. The files can be downloaded from https://hancock.research.fau.eu/download without registration or application. The same dataset is also distributed through The Cancer Imaging Archive: https://www.cancerimagingarchive.net/collection/hancock/

## References

[1] Chen RJ, Ding T, Lu MY, Williamson DFK, Jaume G, Song AH, et al. Towards a general-purpose foundation model for computational pathology. Nature Medicine. 2024;30(3):850–862. 10.1038/s41591-024-02857-3.

[2] Xu H, Usuyama N, Bagga J, Zhang S, Rao R, Naumann T, et al. A whole-slide foundation model for digital pathology from real-world data. Nature. 2024;630:181–188. 10.1038/s41586-024-07441-w.

[3] Lu MY, Chen B, Williamson DFK, Chen RJ, Liang I, Ding T, et al. A visual-language foundation model for computational pathology. Nature Medicine. 2024;30:863–874. 10.1038/s41591-024-02856-4.

[4] Vorontsov E, Bozkurt A, Casson A, Shaikovski G, Zelechowski M, Severson K, et al. A foundation model for clinical-grade computational pathology and rare cancers detection. Nature Medicine. 2024;30(10):2924–2935. 10.1038/s41591-024-03141-0.

[5] Tian R, Hou F, Zhang H, Yu G, Yang P, Li J, et al. Multimodal fusion model for prognostic prediction and radiotherapy response assessment in head and neck squamous cell carcinoma. npj Digital Medicine. 2025;8:302. 10.1038/s41746-025-01712-0.

[6] Lipkova J, Chen RJ, Chen B, Lu MY, Barbieri M, Shao D, et al. Artificial intelligence for multimodal data integration in oncology. Cancer Cell. 2022;40(10):1095–1110. 10.1016/j.ccell.2022.09.012.

[7] Chen RJ, Lu MY, Williamson DFK, Chen TY, Lipkova J, Noor Z, et al. Pan-cancer integrative histology-genomic analysis via multimodal deep learning. Cancer Cell. 2022;40(8):865–878.e6. 10.1016/j.ccell.2022.07.004.

[8] Boehm KM, Khosravi P, Vanguri R, Gao J, Shah SP. Harnessing multimodal data integration to advance precision oncology. Nature Reviews Cancer. 2022;22(2):114–126. 10.1038/s41568-021-00408-3.

[9] Yang H, Yang M, Chen J, Yao G, Zou Q, Jia L. Multimodal deep learning approaches for precision oncology: A comprehensive review. Briefings in Bioinformatics. 2025;26(1):bbae699. 10.1093/bib/bbae699.

[10] Kates-Harbeck D, Kreipe H, Gluz O, Christgen M, Kuemmel S, Graeser M, et al. Multimodal artificial intelligence model from baseline histopathology adds prognostic information for distant recurrence assessment in hormone receptor– positive/human epidermal growth factor receptor 2–negative early breast cancer. JCO Clinical Cancer Informatics. 2025;9:e2400287. 10.1200/CCI-24-00287.

[11] Wang X, Jiang Y, Yang S, Wang F, Zhang X, Wang W, et al. Foundation model for predicting prognosis and adjuvant therapy benefit from digital pathology in GI cancers. Journal of Clinical Oncology. 2025;43(32):3468–3481. 10.1200/JCO-24-01501.

[12] Wong A, Bourega TA, Nicolle R, Elqaderi A, Nowak KM, Light N, et al. Deep learning of histopathology predicts outcomes after surgery for pancreatic cancer. JCO Clinical Cancer Informatics. 2026;10(2):e2500268. 10.1200/CCI-25-00268.

[13] Shamai G, Cohen S, Binenbaum Y, Sabo E, Cretu A, Mayer C, et al. Deep learning on histopathological images to predict breast cancer recurrence risk and chemotherapy benefit: A multicentre, model development and validation study. Lancet Oncology. 2026;27(4):512–526. 10.1016/S1470-2045(25)00727-2.

[14] Varoquaux G, Cheplygina V. Machine learning for medical imaging: Methodological failures and recommendations for the future. npj Digital Medicine. 2022;5:48. 10.1038/s41746-022-00592-y.

[15] Roberts M, Driggs D, Thorpe M, Gilbey J, Yeung M, Ursprung S, et al. Common pitfalls and recommendations for using machine learning to detect and prognosticate for COVID-19 using chest radiographs and CT scans. Nature Machine Intelligence. 2021;3:199–217. 10.1038/s42256-021-00307-0.

[16] Zhang F, Zhong LZ, Zhao X, Dong D, Yao JJ, Wang SY, et al. A deep-learning-based prognostic nomogram integrating microscopic digital pathology and macroscopic magnetic resonance images in nasopharyngeal carcinoma: A multi-cohort study. Therapeutic Advances in Medical Oncology. 2020;12:1758835920971416. 10.1177/1758835920971416.

[17] Hou J, Yi X, Li H, Lu Q, Lin H, Li J, et al. Integrative radiopathomics model for predicting progression-free survival in patients with nonmetastatic nasopharyngeal carcinoma. Journal of Cancer Research and Clinical Oncology. 2024;150(9):415. 10.1007/s00432-024-05930-z.

[18] Song B, Leroy A, Yang K, Dam T, Wang X, Maurya H, et al. Deep learning informed multimodal fusion of radiology and pathology to predict outcomes in HPV-associated oropharyngeal squamous cell carcinoma. eBioMedicine. 2025;114:105663. 10.1016/j.ebiom.2025.105663.

[19] Cai XJ, Peng CR, Ding CY, Cui YY, Gao L, Xu ZX, et al. Tumor cell- and infiltrating immune cell-based supervised learning artificial intelligence multimodal platform for tumor prognosis. npj Precision Oncology. 2025;9(1):348. 10.1038/s41698-025-01125-y.

[20] Belete M, Thakkar N, Khatri I, Guan M, Sun Y, Muthuswamy A, et al. Integrated histopathology–transcriptomic biomarker enhances survival prediction in HNSCC patients treated with immunotherapy. Translational Oncology. 2026;70:102822. 10.1016/j.tranon.2026.102822.

[21] Jennings C, Broad A, Godson L, Clarke E, Westhead D, Treanor D. AI in cancer prognosis: A systematic review of multimodal models combining pathology images and high-throughput omics. Cancer Informatics. 2026;25:11769351261434523. 10.1177/11769351261434523.

[22] Johnson DE, Burtness B, Leemans CR, Lui VWY, Bauman JE, Grandis JR. Head and neck squamous cell carcinoma. Nature Reviews Disease Primers. 2020;6:92. 10.1038/s41572-020-00224-3.

[23] Chow LQM. Head and neck cancer. New England Journal of Medicine. 2020;382(1):60–72. 10.1056/NEJMra1715715.

[24] Bernier J, Domenge C, Ozsahin M, Matuszewska K, Lefébvre JL, Greiner RH, et al. Postoperative irradiation with or without concomitant chemotherapy for locally advanced head and neck cancer. New England Journal of Medicine. 2004;350(19):1945–1952. 10.1056/NEJMoa032641.

[25] Cooper JS, Pajak TF, Forastiere AA, Jacobs J, Campbell BH, Saxman SB, et al. Postoperative concurrent radiotherapy and chemotherapy for high-risk squamous-cell carcinoma of the head and neck. New England Journal of Medicine. 2004;350(19):1937–1944. 10.1056/NEJMoa032646.

[26] Bernier J, Cooper JS, Pajak TF, van Glabbeke M, Bourhis J, Forastiere A, et al. Defining risk levels in locally advanced head and neck cancers: A comparative analysis of concurrent postoperative radiation plus chemotherapy trials of the EORTC (#22931) and RTOG (#9501). Head & Neck. 2005;27(10):843–850. 10.1002/hed.20279.

[27] Schaad N, Berezowska S, Perren A, Hewer E. Impact of template-based synoptic reporting on completeness of surgical pathology reports. Virchows Archiv. 2024;484(1):31–36. 10.1007/s00428-023-03533-6.

[28] Bullock MJ, Beitler JJ, Carlson DL, Fonseca I, Hunt JL, Katabi N, et al. Data set for the reporting of nodal excisions and neck dissection specimens for head and neck tumors: Explanations and recommendations of the guidelines from the International Collaboration on Cancer Reporting. Archives of Pathology & Laboratory Medicine. 2019;143(4):452–462. 10.5858/arpa.2018-0421-SA.

[29] Cheerla A, Gevaert O. Deep learning with multimodal representation for pancancer prognosis prediction. Bioinformatics. 2019;35(14):i446–i454. 10.1093/bioinformatics/btz342.

[30] Chen L, Zeng H, Zhang M, Luo Y, Ma X. Histopathological image and gene expression pattern analysis for predicting molecular features and prognosis of head and neck squamous cell carcinoma. Cancer Medicine. 2021;10(13):4615–4628. 10.1002/cam4.3965.

[31] Klein S, Wuerdemann N, Demers I, Kopp C, Quantius J, Charpentier A, et al. Predicting HPV association using deep learning and regular H&E stains allows granular stratification of oropharyngeal cancer patients. npj Digital Medicine. 2023;6(1):152. 10.1038/s41746-023-00901-z.

[32] Adachi M, Taki T, Kojima M, Sakamoto N, Matsuura K, Hayashi R, et al. Predicting lymph node recurrence in cT1-2N0 tongue squamous cell carcinoma: Collaboration between artificial intelligence and pathologists. Journal of Pathology: Clinical Research. 2024;10(5):e12392. 10.1002/2056-4538.12392.

[33] Cai XJ, Peng CR, Cui YY, Li L, Huang MW, Zhang HY, et al. Identification of genomic alteration and prognosis using pathomics-based artificial intelligence in oral leukoplakia and head and neck squamous cell carcinoma: A multicenter experimental study. International Journal of Surgery. 2025;111(1):426–438. 10.1097/JS9.0000000000002077.

[34] Chen S, Zhang E, Sun F, Gao F, Huang D, Wang D, et al. Deep learning-based multi-cancer analysis for predicting disease-free survival across multiple cancer types. Cancers. 2026;18(18):2948. 10.3390/cancers18182948.

[35] Zhao D, Huang Z, Xu J, Zhang Z, Hess J, Feng B. MGP HNSC32: A H&E morphology-derived 32-gene prognostic signature in head and neck squamous cell carcinoma. Cancer Medicine. 2026;15(11):e72427. 10.1002/cam4.72427.

[36] Shao T, Ni P, Wang C, Li J, Lv X. Prediction of pathological grade of oral squamous cell carcinoma and construction of prognostic model based on deep learning algorithm. Discover Oncology. 2025;16(1):976. 10.1007/s12672-025-02144-8.

[37] Dörrich M, Balk M, Heusinger T, Beyer S, Mirbagheri H, Fischer DJ, et al. A multimodal dataset for precision oncology in head and neck cancer. Nature Communications. 2025;16:7163. 10.1038/s41467-025-62386-6.

[38] Austin PC, Lee DS, Fine JP. Introduction to the analysis of survival data in the presence of competing risks. Circulation. 2016;133(6):601–609. 10.1161/CIRCULATIONAHA.115.017719.

[39] Fine JP, Gray RJ. A proportional hazards model for the subdistribution of a competing risk. Journal of the American Statistical Association. 1999;94(446):496–509. 10.1080/01621459.1999.10474144.

[40] Liebig C, Ayala G, Wilks JA, Berger DH, Albo D. Perineural invasion in cancer: A review of the literature. Cancer. 2009;115(15):3379–3391. 10.1002/cncr.24396.

[41] Huang S, Zhu Y, Cai H, Zhang Y, Hou J. Impact of lymphovascular invasion in oral squamous cell carcinoma: A meta-analysis. Oral Surgery, Oral Medicine, Oral Pathology and Oral Radiology. 2021;131(3):319–328.e1. 10.1016/j.oooo.2020.10.026.

[42] Wittekind C, Compton C, Quirke P, Nagtegaal I, Merkel S, Hermanek P, et al. A uniform residual tumor (R) classification: Integration of the R classification and the circumferential margin status. Cancer. 2009;115(15):3483–3488. 10.1002/cncr.24320.

[43] Lewis JS, Beadle B, Bishop JA, Chernock RD, Colasacco C, Lacchetti C, et al. Human papillomavirus testing in head and neck carcinomas: Guideline from the College of American Pathologists. Archives of Pathology & Laboratory Medicine. 2018;142(5):559–597. 10.5858/arpa.2017-0286-CP.

[44] Davidson-Pilon C. Lifelines: Survival analysis in Python. Journal of Open Source Software. 2019;4(40):1317. 10.21105/joss.01317.

[45] Harrell FE, Lee KL, Mark DB. Multivariable prognostic models: Issues in developing models, evaluating assumptions and adequacy, and measuring and reducing errors. Statistics in Medicine. 1996;15(4):361–387. 10.1002/(SICI)1097-0258(19960229)15:4?361::AID-SIM168?3.0.CO;2-4.

[46] Hernán MA, Hernández-Díaz S, Robins JM. A structural approach to selection bias. Epidemiology. 2004;15(5):615–625. 10.1097/01.ede.0000135174.63482.43.

[47] Kang L, Chen W, Petrick NA, Gallas BD. Comparing two correlated C indices with right-censored survival outcome: A one-shot nonparametric approach. Statistics in Medicine. 2015;34(4):685–703. 10.1002/sim.6370.

[48] Therneau TM, Grambsch PM, Fleming TR. Martingale-based residuals for survival models. Biometrika. 1990;77(1):147–160. 10.1093/biomet/77.1.147.

[49] Collins GS, Moons KGM, Dhiman P, Riley RD, Beam AL, Van Calster B, et al. TRIPOD+AI statement: Updated guidance for reporting clinical prediction models that use regression or machine learning methods. BMJ. 2024;385:e078378. 10.1136/bmj-2023-078378.

[50] Volkmann A, De Bin R, Sauerbrei W, Boulesteix AL. A plea for taking all available clinical information into account when assessing the predictive value of omics data. BMC Medical Research Methodology. 2019;19(1):162. 10.1186/s12874-019-0802-0.

[51] Shao Y, Bazargani R, Karimi D, Wang J, Fazli L, Goldenberg SL, et al. Prostate cancer risk stratification by digital histopathology and deep learning. JCO Clinical Cancer Informatics. 2024;8:e2300184. 10.1200/CCI.23.00184.

[52] Steyerberg EW, Vickers AJ, Cook NR, Gerds T, Gonen M, Obuchowski N, et al. Assessing the performance of prediction models: A framework for traditional and novel measures. Epidemiology. 2010;21(1):128–138. 10.1097/EDE.0b013e3181c30fb2.

[53] Binder H, Schumacher M. Allowing for mandatory covariates in boosting estimation of sparse high-dimensional survival models. BMC Bioinformatics. 2008;9:14. 10.1186/1471-2105-9-14.

[54] O’Sullivan B, Huang SH, Su J, Garden AS, Sturgis EM, Dahlstrom K, et al. Development and validation of a staging system for HPV-related oropharyngeal cancer by the International Collaboration on Oropharyngeal cancer Network for Staging (ICON-S): A multicentre cohort study. Lancet Oncology. 2016;17(4):440–451. 10.1016/S1470-2045(15)00560-4.

[55] Ilse M, Tomczak JM, Welling M. Attention-based deep multiple instance learning. In: Proceedings of the 35th International Conference on Machine Learning (ICML). vol. 80 of Proceedings of Machine Learning Research; 2018. p. 2127–2136. Available from: https://proceedings.mlr.press/v80/ilse18a.html.

[56] Kist A, Dörrich M, Balk M, Matek C, Hartmann A, Eckstein M, et al. Multimodal Head and Neck cancer dataset (HANCOCK) (Version 1) [Data set]. The Cancer Imaging Archive; 2025. Available from: 10.7937/RCTY-5H16.

