## Supplementary Information for "Do whole-slide foundation-model embeddings improve clinicopathologic prognostic models in head and neck cancer?"


#### Supplementary Notes

The following analyses (computed, except where stated, for cancer-specific survival, the endpoint with the most modalities) support the criterion for added prognostic value and the choice of comparator. None changes a main-text conclusion. In these notes, the “main analysis” is the design of the WSI comparisons in Table 1 of the main text, and “our first analysis” is the earlier design described in Note S12.

##### ***S1. $R^2$ of our first analysis against a permutation test.***

This note checks the $R^2$ of our first analysis (Note S12), whose Clin+Path model used a fixed penalty of 1. Against 1,000 permutations of the modality features in the training patients, lymph-node WSI's observed $R^2$ was below zero in all three seeds but above the mean of the permuted values, with p = 0.267, 0.425 and 0.218 (each the mean over 21 orders of 1,000 permutations; Table S1). Blood was above the 95th percentile of the permuted values ($p \leq 0.012$) yet gave a $\Delta c$ of $-0.023$. Primary-tumor WSI's observed $R^2$ was positive in all three seeds but below the threshold of 0.05 used in our first analysis, with p = 0.081, 0.049 and 0.009. In Table S1, $R^2$ is the observed value in the test patients, and p is the probability that a permuted $R^2$ exceeds it. We counted an observed $R^2$ as above chance when it exceeded the 95th percentile of the permuted values. For the WSI rows, p is the mean over 21 orders of 1,000 permutations (21,000 in all), and the 95th percentile is that of the first order. Lymph-node WSI uses all 369 patients with a lymph-node slide (73 test patients, 14 events), primary-tumor WSI all 701 patients with a primary-tumor slide (146 test patients, 24 events), and blood the full cohort (152 test patients, 25 events).

**Table S1** In a permutation test of $R^2$ in our first analysis, lymph-node WSI was below the 95th percentile of the permuted values in every seed, blood above it in every seed, and primary-tumor WSI above it in two of three seeds. Abbreviations: $R^2$, coefficient of determination; WSI, whole-slide images.

| Modality | Seed | Observed $R^2$ | 95th percentile, permuted | $p$ |
|---|---|---|---|---|
| Lymph-node WSI | 42 | −0.015 | 0.043 | 0.267 |
| | 7 | −0.042 | 0.038 | 0.425 |
| | 123 | −0.011 | 0.040 | 0.218 |
| Blood | 42 | 0.021 | 0.008 | 0.012 |
| | 7 | 0.036 | 0.015 | 0.004 |
| | 123 | 0.028 | 0.010 | 0.004 |
| Primary-tumor WSI | 42 | 0.013 | 0.020 | 0.081 |
| | 7 | 0.024 | 0.022 | 0.049 |
| | 123 | 0.047 | 0.024 | 0.009 |

##### ***S2. $R^2$ in training, validation and test patients.***

This note also checks $R^2$ from our first analysis. Recomputing the $R^2$ on the training, validation and test patients (Table S2), lymph-node WSI was positive in training (0.089 to 0.114) but negative in validation and test in all three seeds. Primary-tumor WSI was positive in training (0.042 to 0.049) and negative in validation in all three seeds, and positive but below 0.05 in test patients. Blood was below 0.05 in validation and test patients. A ridge model ($\alpha = 1$) predicts the martingale residuals from the 16 leading principal components of the modality. Training $R^2$ is computed in the patients used for fitting, and validation and test $R^2$ in patients not used for fitting. The patients are those of Table S1.

**Table S2** $R^2$ in our first analysis was lower in validation patients than in training patients for every modality and seed. Abbreviations: $R^2$, coefficient of determination; WSI, whole-slide images.

| Modality | Seed | $R^2$ training | $R^2$ validation | $R^2$ test |
|---|---|---|---|---|
| Lymph-node WSI | 42 | 0.102 | −0.067 | −0.015 |
| | 7 | 0.114 | −0.228 | −0.042 |
| | 123 | 0.089 | −0.072 | −0.011 |
| Blood | 42 | 0.059 | 0.028 | 0.021 |
| | 7 | 0.060 | 0.027 | 0.036 |
| | 123 | 0.058 | −0.035 | 0.028 |
| Primary-tumor WSI | 42 | 0.042 | −0.018 | 0.013 |
| | 7 | 0.043 | −0.055 | 0.024 |
| | 123 | 0.049 | −0.171 | 0.047 |

##### *S3. Competing risks and proportional hazards for cancer-specific survival.*

For cancer-specific survival, a Fine–Gray subdistribution model [1] gave hazard ratios on the same side of 1 as the cause-specific Cox model for four of its five covariates: T category (T3 or T4 against T1 or T2), nodal status (node-positive against node-negative), sex and tumor site (oropharynx against other sites). For age (per standard deviation), the Fine–Gray model gave 0.999 and the cause-specific Cox model 1.005. Both models used a penalty of 1 (Note S15), which pulls hazard ratios toward 1. The Fine–Gray model was fitted on 3,133 rows: one for each of the 608 patients with complete values for the five covariates, and 2,525 more for the 69 of them whose deaths were recorded as not tumor-specific. The cause-specific Cox model had one row per patient. The lifelines package multiplies the penalty by the number of rows, so the penalty pulled the Fine–Gray hazard ratios harder. With all Clin+Path features, seed 42 and a penalty of 1, a second Fine–Gray model had a concordance index of 0.741 in the test patients, against 0.764 for the Clin+Path model. The Aalen–Johansen cumulative incidence at 60 months was 0.193 for cancer death versus 0.099 for non-cancer death. The two Fine–Gray models, the cause-specific Cox model and the cumulative incidence censored deaths of unknown cause. The Clin+Path model counts them as events (Note S15), so its concordance index is based on 25 events in the test patients, against 22 for the second Fine–Gray model. In three Cox models for cancer-specific survival, the test of proportional hazards for all covariates together gave $p > 0.90$ in each model, and no covariate’s own test gave $p < 0.05$. The first model was the cause-specific Cox model above, in all patients with complete values for its five covariates ($n = 608$; 101 deaths recorded as tumor-specific), each patient once. The second model added HPV status, in the 303 of these patients tested for HPV (46 such deaths). All 303 had oropharyngeal cancer, so the site covariate was dropped. The second model also censored deaths of unknown cause. The third model had the 86 encoded Clin+Path features that were not constant across its patients and counted deaths of unknown cause as events. It used 854 rows: the 611 training and 152 test patients, and again the 91 training patients that seed 42 sets aside for validation. These 91 patients enter twice, so the third model’s $p$-values are too small. Even so, no test showed a violation.

##### ***S4. Why we used a linear Cox model rather than a deep neural network.***

The deep model is a discrete-time neural survival model [2]. A 40-trial Bayesian hyperparameter search over architecture, dropout, learning rate, and regularization matched the fixed configuration's performance without beating it (best validation $c = 0.788$ versus 0.791 fixed) and changed the concordance index in the test patients by $-0.001$. The selected configuration differed from the fixed one on five of nine settings, among them encoder depth, dropout and learning rate. Nothing in that search closed the gap to the linear Clin+Path model: the deep clinical-only model reaches $c = 0.720 \pm 0.010$ (mean $\pm$ standard deviation) over ten runs spanning nine distinct seeds on cancer-specific survival, against 0.771 for the Clin+Path model on the same endpoint. That is why we compared each added modality with the linear Clin+Path model rather than with the deep model. (This deep-model value equals the Clin+Path model's 0.720 for recurrence; the two are different quantities on different endpoints.) Testing WSI against the weaker network would have credited WSI with the difference between the network's 0.720 and the linear model's 0.771. Non-linear models such as neural networks also rarely outperform penalized regression on tabular clinical data [3].

##### ***S5. The WSI+tissue-microarray comparison with other model architectures.***

Adding tissue microarrays to WSI (Note S13) gave no detectable gain with intermediate, deep-joint, early (raw-concatenation) or late (score-averaging) fusion. Widening the input without adding signal only inflated seed-to-seed variance: the WSI reference model's concordance index in the test patients varied by $\pm 0.024$ across seeds, the early raw-concatenation variant by $\pm 0.136$ (standard deviations). This contrast is between the reference and the widest-input architecture, not between successive depths.

##### ***S6. One alternative-pooling check.***

On cancer-specific survival, a single deep-model run on the default split (seed 42) that replaced the mean-pooled slide embeddings with gated attention-based multiple-instance pooling [4] reached a concordance index of 0.640 in the 150 test patients with at least one slide, below the 0.701 of a deep model without WSI input trained on the same split and scored on all 152 test patients. Both runs took as tabular input the 25 Clin+Path variables plus four tissue-microarray immune-cell densities (CD3 and CD8, tumor center and invasion front), and both used an earlier network configuration than the deep clinical-only model of Note S4. No paired bootstrap interval, martingale $R^2$ or further seeds were computed for this comparison, so it is a descriptive check outside the criterion of Note S8. It was not repeated on recurrence or with the other architectures of Note S5.

##### ***S7. The variables of the Clin+Path model.***

Table S3 enumerates the 25 source variables of the Clin+Path model (8 clinical and 17 pathological fields, named as in the HANCOCK structured data) and their expansion to seed 42's 101 encoded features. Numeric fields were zero-filled and standardized; categorical fields were one-hot encoded with an explicit level for missing or not-assessed values (so, for example, NX nodal category and untested HPV/p16 enter as their own indicators). Two numeric fields have missing values. The number of positive lymph nodes is missing for 152 of the 763 patients. All 152 have 0 resected lymph nodes recorded. Zero-filling gives them 0 positive nodes, the value of the node-negative patients. The NX indicator marks them. Infiltration depth is missing for 137 patients (larynx 50, oropharynx 48, hypopharynx 22, oral cavity 16 and unknown primary 1), and no indicator marks them. Zero-filling gives these 137 patients a depth of 0 mm, the value recorded for one other patient. Seeds 42 and 7 give 101 features and seed 123 gives 100, because a category counts only if it occurs in that seed's fitted patients. For example, seed 123's fitted patients include no pN1a. The number follows from this encoding, not from a selection. Features that are constant in a seed's fitted patients (for example the single-valued treatment-intent and treatment-modality fields, and all-zero missing-indicator levels) are removed before fitting, which leaves 85, 85 and 84 in all patients, 81 to 83 in the patients with a primary-tumor slide and 76 to 78 in the patients with a lymph-node slide. T and N category were recorded largely under the TNM edition being used at diagnosis: earlier editions through 2016 and the eighth [5, 6] from 2017. HANCOCK does not record the edition.

**Table S3** The 25 variables of the Clin+Path model give 101 encoded features in seed 42. Abbreviations: cat, one-hot categorical; Enc., number of encoded features; num, standardized numeric.

| Field | Description | Type | Enc. |
| --- | --- | --- | --- |
| *Clinical (8 fields, 17* features*)* | | | |
| `age_at_initial_diagnosis` | Age at diagnosis (years) | num | 1 |
| `year_of_initial_diagnosis` | Calendar year of diagnosis | num | 1 |
| `sex` | Patient sex | cat | 3 |
| `smoking_status` | Smoking history | cat | 4 |
| `primarily_metastasis` | Distant metastasis at diagnosis | cat | 3 |
| `days_to_first_treatment` | Days from diagnosis to first treatment | num | 1 |
| `first_treatment_intent` | First-treatment intent (curative) | cat | 2 |
| `first_treatment_modality` | First-treatment modality (surgery) | cat | 2 |
| *Pathological (17 fields, 84* features*)* | | | |
| `primary_tumor_site` | Primary tumor site | cat | 6 |
| `pT_stage` | Pathological T category | cat | 9 |
| `pN_stage` | Pathological N category | cat | 11 |
| `grading` | Tumor grade | cat | 5 |
| `hpv_association_p16` | HPV/p16 status | cat | 4 |
| `histologic_type` | Histologic subtype | cat | 7 |
| `number_of_positive_lymph_nodes` | Positive lymph nodes (count) | num | 1 |
| `number_of_resected_lymph_nodes` | Resected lymph nodes (count) | num | 1 |
| `perinodal_invasion` | Extranodal extension | cat | 3 |
| `lymphovascular_invasion_L` | Lymphovascular invasion (L) | cat | 3 |
| `vascular_invasion_V` | Vascular invasion (V) | cat | 3 |
| `perineural_invasion_Pn` | Perineural invasion (Pn) | cat | 3 |
| `resection_status` | Resection status (R0–RX) | cat | 5 |
| `resection_status_carcinoma_in_situ` | CIS resection status | cat | 4 |
| `carcinoma_in_situ` | Carcinoma in situ present | cat | 3 |
| `closest_resection_margin_in_cm` | Closest margin (cm; string-coded) | cat | 15 |
| `infiltration_depth_in_mm` | Infiltration depth (mm) | num | 1 |
| *Total: 25 source fields* | | | 101 |

##### ***S8. The criterion for added prognostic value in full.***

The criterion is that the 95% confidence interval (CI) of $\Delta c$ lies above zero in at least two of the three seeds. We also report two measures without a threshold: the concordance index of a Cox model using the modality alone, and the $R^2$ of martingale residuals. For cancer-specific survival, the concordance index of the modality alone ranged across the three seeds from 0.638 to 0.713 for primary-tumor WSI, from 0.602 to 0.703 for lymph-node WSI and from 0.621 to 0.633 for blood biomarkers. For recurrence, it ranged from 0.539 to 0.565 for primary-tumor WSI and from 0.675 to 0.695 for lymph-node WSI. *Martingale-residual $R^2$:* we form the Cox martingale residuals of the Clin+Path model [7] ($M_i = \delta_i - \hat{\Lambda}(T_i \mid X_i)$), ridge-regress ($\alpha = 1$) the training patients' residuals on the modality's principal components, and report the coefficient of determination of that fit in the test patients. A martingale residual is, for each patient, the observed outcome (1 for an event, 0 if censored) minus the number of events the Clin+Path model expects by the end of that patient's follow-up. *Paired bootstrap:* $B = 10{,}000$ resamples (500 for the intervals listed two paragraphs below) in each of the seeds $\{42, 7, 123\}$, resampling patients with replacement separately within the event and censored strata so each resample preserves the event count, then applying the same resampled indices to both risk scores; we summarize by the 2.5th–97.5th percentile interval. Because both models are scored on the same patients, this interval is narrower than one formed from two separate concordance indexes. The interval is formed per seed. The range given in Table 1 of the main text runs from the lowest lower bound to the highest upper bound of the three seeds' intervals. It is not itself a 95% CI, and a range that spans zero does not mean that every seed's interval did.

Until November 2026, every paired interval came from 500 resamples. A bound computed from a finite number of resamples has a random error, its Monte Carlo error. Several bounds lay close to zero. We therefore recomputed the paired intervals with 10,000 resamples per seed for the four WSI comparisons of Table 1 of the main text, in both analyses and by nodal stage (Tables S4 and S5), and for the two staging comparisons. We used the same code and random-number generators. Before this run, we decided to report its intervals whichever way the counts moved. For the WSI comparisons we used the stored risk scores. For the two staging comparisons we refitted the linear models, which reproduced the stored concordance indexes and 500-resample intervals. Three counts changed. The 95% CI of the Clin+Path model's $\Delta c$ over the staging-only model lay above zero in all three seeds instead of two (seed 123: $-0.004$ to $+0.196$ with 500 resamples, $+0.002$ to $+0.205$ with 10,000). Over staging plus age and sex, the 95% CI lay above zero in two seeds instead of three (seed 123: $+0.002$ to $+0.211$ with 500 resamples, $-0.003$ to $+0.214$ with 10,000). For primary-tumor WSI on recurrence in node-negative test patients, two seeds' intervals lay below zero in our first analysis instead of one (Table S5). No count of a WSI comparison in all test patients changed. For each new bound we also computed a 95% interval for the value it would take with unlimited resamples. For three bounds this interval includes zero, so with more resamples they could fall on either side of zero: the lower bound of the staging-only comparison in seed 123 ($+0.002$) and, in node-negative test patients, the lower bound of primary-tumor WSI on cancer-specific survival in the main analysis (seed 123, exactly 0.000) and the upper bound of primary-tumor WSI on recurrence in our first analysis (seed 42, $-0.006$).

Two kinds of interval keep their 500 resamples. Intervals of a single model's concordance index or integrated Brier score were not recomputed, because no criterion rests on them. Paired intervals whose risk scores were not stored were not recomputed either, because that would have meant fitting models with an added modality again after the results were known. These are blood biomarkers, the 323 patients with both slide types (Note S16), the 10 patients of Note S17, the lymph-node ratio (Note S10) and the WSI+tissue-microarray comparison (Note S13). Seven bounds of these two kinds lie within two Monte Carlo errors of their threshold, zero for a paired interval and 0.50 for a single model's concordance index, so more resamples could move them to the other side. We estimated each error from the width of its interval. The seven are: lymph-node WSI in the 323 patients, seed 7 (lower bounds $+0.012$ in our first analysis and $+0.002$ in the main analysis); primary-tumor WSI in the 323 patients, seed 42, first analysis (upper bound $-0.007$); with the 10 patients of Note S17, seed 123, first analysis, primary-tumor WSI (upper bound $+0.005$) and lymph-node WSI (lower bound $-0.002$); tissue microarrays added to WSI with the deep two-layer joint encoder, seed 123 (lower bound $-0.009$); and lymph-node WSI alone for cancer-specific survival, seed 42 (lower bound 0.505).

No adjustment for multiple comparisons was made. In the main analysis, no added modality met the criterion, so the lack of adjustment cannot have produced a false claim of added value for the WSI comparisons. The staging-only comparison met the criterion without adjustment.

Our first analysis of cancer-specific survival (5 May 2026) also required the modality alone to reach a concordance index above 0.60 in every seed before the comparison was run. The value came from our first diagnostic run (30 April 2026). A published banding grades a concordance index below 0.60 as poor [8], but we found no source for using such a value to select comparisons. The recurrence analysis (July 2026) did not use it, and we recorded no reason. We no longer use it as a criterion, because it was measured in the same test patients as $\Delta c$. Applied to recurrence, it would have removed primary-tumor WSI (0.539 to 0.565), the comparison with the most test events (33). In Table 1 of the main text it excluded no WSI comparison for cancer-specific survival (lowest value 0.602, lymph-node WSI, seed 7, 95% CI 0.443 to 0.780). In the 323 patients with both slide types it excluded primary-tumor WSI (0.523 to 0.581), although that modality reached 0.638 to 0.713 in all 701 patients with its slide.

The code of our first analysis, in the earliest version we kept (July 2026), labeled a modality as adding value when, in at least two of the three seeds, the $\Delta c$ interval lay above zero and $R^2$ was above 0.05 in the same seed. Our analysis log of 6 May 2026 reported that no modality met this rule in all three seeds, and our text from September 2026 required all three for $\Delta c$ and gave no count for $R^2$. No WSI comparison in Table 1 of the main text and no comparison in Table S4 met both criteria in more than one seed. We now use $\Delta c$ alone, for two reasons. Both measures test whether the modality adds to the Clin+Path model, and requiring both can only lower power [9]. $R^2$ also moved with the Clin+Path model's penalty: for lymph-node WSI on recurrence, in the same patients and with the same 16 components, it was $+0.018$ with a penalty of

1 and +0.080 with a penalty of 5. We now use the code's count of at least two of three seeds, and we apply it to every comparison, including the staging-only comparison. The seeds share one test set, so they show how much a result depends on the training patients and are not independent tests. If each 95% CI has correct coverage, the chance that it lies above zero when the modality adds nothing is 2.5%, and the chance that at least two of three do is at most 3.75%, whatever the dependence between seeds. We made both choices after seeing the results. With the 500 resamples we used then, the staging-only comparison met the criterion in two of three seeds and would not have met it if we had required all three (seed 123: $-0.004$ to $+0.196$). We therefore report, for every comparison, how many seeds' intervals lay above zero. Two comparisons of our first analysis for cancer-specific survival also met the criterion: lymph-node WSI in the 323 patients with both slide types (69 test patients, 13 events) and primary-tumor WSI in the 45 node-negative test patients (5 events). In the main analysis, no added modality had more than one seed's interval above zero, in all test patients, by nodal stage or in the 323 patients.

We set the criteria in steps, after looking at results on the same test patients. On 30 April 2026 a single fit compared the models by a change in concordance index of at least 0.02, with $R^2$ as supporting evidence. It gave $+0.040$ for lymph-node WSI and $+0.016$ for primary-tumor WSI, with $R^2$ of $-0.036$ and $-0.003$. The value for lymph-node WSI met that rule. The same day, after seeing these values, we also required $R^2$ above zero, which it did not meet. On 5 May 2026 we replaced this by three seeds, the paired bootstrap and $R^2$ above 0.05, and kept the minimum of 0.60 from the diagnostics of 30 April. The written instructions for that run were not kept. In July 2026 we reused the $R^2$ and $\Delta c$ criteria for recurrence, before its WSI results. In October 2026, after a co-author's review, we moved the cancer-specific comparisons to all patients with each slide (Note S16). In November 2026 we changed the main analysis to its present design (Note S12) and made $\Delta c$ in at least two of three seeds the only criterion. We prepared no protocol in advance and did not register the study.

##### *S9. Minimum-detectable-effect derivation.*

No formula gives the standard error of a censored concordance difference from the number of events alone, so we anchored the concordance standard error to this cohort's observed bootstrap, $\mathrm{SE}_c(E) = 0.0369\surd(25/E)$ for $E$ expected events. We combined the standard errors of the concordance indexes of the two compared models by the paired-bootstrap relation $\mathrm{SE}_{\Delta c} = \mathrm{SE}_c\sqrt{2\,(1-\rho)}$, where $\rho$ is the correlation between the two concordance indexes over bootstrap resamples. From these we computed the minimum detectable effect at 80% power across cohorts and values of $\rho$. The values reported here use $\rho = 0.7$, a moderate correlation. The analytical curve was validated against a bivariate-normal Monte Carlo ($N = 2000$ trials, $B = 500$ resamples), which agreed to a root-mean-square error of 0.009 in power. The resulting minimum detectable paired $\Delta c$ for cancer-specific survival is 0.080 for comparisons in all 152 test patients (25 events), 0.082 for primary-tumor WSI (146 test patients, 24 events), 0.107 for lymph-node WSI (73 test patients, 14 events) and 0.179 for primary-tumor WSI in the 45 node-negative test patients (5 events). For recurrence, it is 0.102 in the 148 test patients of the recurrence analysis (35 events; the same formula applied to the measured recurrence bootstrap standard error, 0.047). Table S5 (Note S16) gives the minimum detectable effect of each cancer-specific comparison by nodal stage. The formula is an approximation. Averaged over the seeds, the observed 95% CIs of $\Delta c$ for cancer-specific survival in Table S5 were wider than the formula predicts in our first analysis, except for primary-tumor WSI in node-negative patients, and narrower than it predicts in the main analysis. The criterion (Note S8) uses the observed intervals. We computed the minimum detectable effect after the analysis, to describe what the study could detect. In the main analysis, the risk scores of the Clin+Path model and the model with the added modality correlated at 0.966 to 0.993 in 11 of 12 fits with WSI (0.974 to 0.984 in the six lymph-node fits) and at 0.858 in the twelfth. We keep the formula's values and do not derive a smaller minimum detectable effect from the narrower intervals, because the one penalty that covers the Clin+Path features and the added components may narrow the intervals by shrinking those components (Note S12). We did not test this. The minimum detectable effect gives 80% power for one interval. If the three seeds were independent, the same effect would give 90% power for at least two of three intervals and 51% for all three. If the seeds were identical, it would give 80% for either. Comparisons of concordance indexes also have low power in general [9, 10].

##### *S10. Proportional hazards, lymph-node ratio and integrated Brier score.*

We tested proportional hazards (the assumption that a covariate's effect on risk stays constant over follow-up) for nodal category (N0, N1, N2 and N3) on recurrence with the scaled Schoenfeld (Grambsch–Therneau) test [11]. Every nodal category gave $p > 0.05$ (for example $p = 0.87$ for N2 and $p = 0.95$ for N3), with monotonic hazard ratios of 1.25, 1.74, and 3.90 for N1, N2, and N3. No test showed a violation of proportional hazards in the three cancer-specific survival models of Note S3. We did not test proportional hazards in the models with added WSI embeddings. We separately tested whether the lymph-node ratio (positive over resected nodes) [12, 13] adds over the node counts already in the report: although prognostic on its own (hazard ratio 1.27 per standard deviation, 95% CI 1.16 to 1.38, a Wald interval reconstructed from the hazard ratio and its p value, $p < 10^{-7}$), its marginal contribution was $\Delta c = +0.008$ with interval $-0.051$ to $+0.066$ and $R^2 = 0.038$. The integrated Brier score [14] for recurrence combines discrimination and calibration. We computed it from the Clin+Path model's predicted survival curves over its discrete-time bin grid using inverse-probability-of-censoring weighting with an event-stratified bootstrap interval ($B = 500$). The Clin+Path model scored 0.147 (per-seed 0.145 to 0.149, with 95% CIs spanning 0.124 to 0.169). The score is integrated over bin midpoints falling strictly between the first event time and 95% of maximum follow-up, and the censoring distribution is estimated in the test patients. Lower is better, but we report this descriptively: no universal Brier threshold defines a good score, and we did not compute a Kaplan–Meier reference score for comparison. We did not assess calibration on its own.

##### ***S11. Models with the Clin+Path variables by tumor site.***

For cancer-specific survival, we fitted and tested models with the Clin+Path variables outside the oropharynx and in the oropharynx separately. Each model was fitted with a fixed penalty of 1 on its seed's 85% of the training set, restricted to the patients outside or in the oropharynx. Outside the oropharynx (78 test patients, 16 events), the concordance indexes in seeds 42, 7 and 123 were 0.825 (95% CI 0.740 to 0.899), 0.842 (0.760 to 0.918) and 0.834 (0.745 to 0.910), with a mean of 0.833. In the oropharynx (43% of the cohort; 74 test patients, 9 events), they were 0.588 (0.448 to 0.724), 0.652 (0.483 to 0.788) and 0.606 (0.419 to 0.759), with a mean of 0.615, and every seed's 95% CI included 0.50. In a published trial analysis of oropharyngeal cancer, HPV status was an independent prognostic factor (adjusted hazard ratio for death 0.42) [15]. In HANCOCK, HPV/p16 status was tested in 330 of the 331 patients with oropharyngeal cancer, in the 2 with cancer of unknown primary and in none of the 430 with cancer of the larynx, oral cavity or hypopharynx. Of the 74 oropharyngeal test patients, 30 were HPV/p16-positive and 44 HPV/p16-negative, with 2 and 7 of the 9 events. Testing WSI in the oropharyngeal patients, or separately by HPV/p16 status, would need more events than this cohort has: the minimum detectable effect is 0.107 for 14 test events and 0.179 for 5 (Note S9).

##### ***S12. Our first analysis and the reason for the main analysis.***

Our first analysis differed from the main analysis in two ways. The model with the added modality compressed the Clin+Path features to 16 principal components. It chose its penalty by cross-validation, whereas the Clin+Path model used a fixed penalty of 1. We set up the first analysis this way on 5 May 2026. Three days earlier we had moved the Clin+Path model to all its features, because they gave a concordance index of 0.771 with a penalty of 1, against 0.751 for 16 components with a penalty of 0.1, in the same test patients. We did not move the other model, and we recorded no reason. Each difference can raise or lower $\Delta c$, so the first analysis's $\Delta c$ does not measure the added modality alone. We added the main analysis's design in August 2026 as a sensitivity analysis and made it the main analysis in November 2026, after both had been run. To see what the fixed penalty of 1 did to the Clin+Path model's concordance index, we used the main analysis's comparison with blood biomarkers, which included all 763 patients (Note S13). In seeds 42, 7 and 123, cross-validation chose penalties of 2, 2 and 1 for the Clin+Path model, and the Clin+Path model's concordance index for cancer-specific survival in the 152 test patients was 0.756, 0.764 and 0.774 (mean 0.764), against a mean of 0.771 with the fixed penalty of 1.

In the main analysis, the model with the added modality contains all Clin+Path features unchanged, plus the 16 principal components of the modality, and both models choose their penalty by the same cross-validation. The patients, the training and test sets, the three seeds, the 16 principal components of each modality and the paired bootstrap (stratified by event, with 10,000 resamples for the WSI comparisons and 500 for blood biomarkers) were the same in both analyses, so differences between the two halves of Table S4 come from the model setup alone. In Table S4, $\Delta c$ and $R^2$ are means over the three seeds, and “Seeds above 0” is the number of seeds, of three, whose 95%

CI for $\Delta c$ lies entirely above zero. Test patients and events: cancer-specific primary-tumor WSI, patients with a primary-tumor slide (146 and 24); blood biomarkers, all patients (152 and 25); recurrence primary-tumor WSI, patients with a primary-tumor slide (142 and 33); lymph-node WSI, patients with a lymph-node slide (71 and 17 for recurrence, 73 and 14 for cancer-specific survival).

In the main analysis, every mean $\Delta c$ was closer to zero than in the first analysis, and all 15 intervals (the five comparisons of Table S4, three seeds each) were narrower. Two intervals that had included zero lay above it (Table S4). For cancer-specific survival, the $\Delta c$ of primary-tumor WSI was $+0.038$ in the first analysis and $+0.015$ in the main analysis, and that of lymph-node WSI $+0.054$ and $+0.048$. For recurrence, the $\Delta c$ of lymph-node WSI was $+0.036$ and $+0.010$. Every $\Delta c$ in Table S4 lies between $-0.035$ and $+0.054$, so none reaches 0.080, the smallest minimum detectable effect in Note S9. In the five comparisons of Table S4, no modality had a $\Delta c$ interval above zero in any seed in the first analysis, and none had one above zero in more than one seed in the main analysis, so none met the criterion in either analysis. In the model with the added modality, one penalty covers the Clin+Path features and the added components, so the components are shrunk as strongly as those features. The risk scores of the Clin+Path model and the model with the added modality were more alike than in the first analysis (Pearson correlation 0.966 to 0.993 in 11 of 12 fits with WSI and 0.858 in the twelfth, against 0.710 to 0.877). We did not test a penalty set separately for the added components.

In the main analysis, the $R^2$ of lymph-node WSI for recurrence was above 0.05 in every seed (mean $+0.080$, against $+0.018$ in the first analysis). $R^2$ is computed from the martingale residuals of the Clin+Path model, and these changed because that model's penalty is now chosen by cross-validation. For cancer-specific survival, the mean $R^2$ of lymph-node WSI was negative in both analyses ($-0.023$ and $-0.012$). In Table S4, one seed had both a $\Delta c$ interval above zero and an $R^2$ above 0.05: seed 123, for primary-tumor WSI and cancer-specific survival in the main analysis, with a $\Delta c$ interval of $+0.003$ to $+0.039$ and an $R^2$ of 0.058.

Two results changed sign between the analyses. The $\Delta c$ of primary-tumor WSI on recurrence was $-0.035$ in the first analysis (intervals together $-0.104$ to $+0.023$) and $+0.002$ in the main analysis ($-0.067$ to $+0.045$). The $\Delta c$ of blood biomarkers on cancer-specific survival was $-0.023$ ($-0.111$ to $+0.060$) and $+0.007$ ($-0.023$ to $+0.050$). For both modalities, every seed's interval included zero in both analyses.

**Table S4** No added modality met the criterion for added value in our first analysis or in the main analysis. Abbreviations: CSS, cancer-specific survival; $\Delta c$, change in concordance index of the model with the added modality; $R^2$, coefficient of determination; WSI, whole-slide images.

| | | First analysis | | | Main analysis | | |
|---|---|---|---|---|---|---|---|
| Endpoint | Modality | $\Delta c$ | $R^2$ | Seeds above 0 | $\Delta c$ | $R^2$ | Seeds above 0 |
| CSS | Lymph-node WSI | +0.054 | −0.023 | 0/3 | +0.048 | −0.012 | 1/3 |
| CSS | Primary-tumor WSI | +0.038 | +0.028 | 0/3 | +0.015 | +0.034 | 1/3 |
| CSS | Blood biomarkers | −0.023 | +0.029 | 0/3 | +0.007 | +0.030 | 0/3 |
| Recurrence | Primary-tumor WSI | −0.035 | −0.034 | 0/3 | +0.002 | −0.031 | 0/3 |
| Recurrence | Lymph-node WSI | +0.036 | +0.018 | 0/3 | +0.010 | +0.080 | 0/3 |

##### *S13. Blood biomarkers and the WSI+tissue-microarray comparison.*

Blood biomarkers are routine laboratory values and test no part of our hypothesis, which is about WSI, so they are not in the main text. The WSI+tissue-microarray comparison has no Clin+Path model and is not in the main text either. In the main analysis, blood biomarkers gave a mean $\Delta c$ of +0.007 (−0.023 to +0.050) on cancer-specific survival, with every seed's interval including zero, a mean $R^2$ of +0.030 and a concordance index of 0.627 alone. In our first analysis, the $\Delta c$ was −0.023 (−0.111 to +0.060) and the mean $R^2$ +0.029 (Note S12). Their comparison used all 763 patients (152 test patients, 25 events), whereas each WSI comparison used only the patients with that slide. The WSI+tissue-microarray comparison is a different one: it adds tissue microarrays to a WSI model that used both slide types, both models fitted as discrete-time neural networks rather than linear Cox, with no Clin+Path model on either side and hence no $R^2$ measure. The tissue-microarray measurements were the densities of CD3 and CD8 immune cells in the tumor center and at the invasion front, taken from the feature files in HANCOCK's code repository (https://github.com/ankilab/HANCOCK_MultimodalDataset). This comparison used the 323 patients with both slide types (69 test patients, 13 events). All four architectures tested (intermediate fusion, a deep two-layer joint encoder, early raw-concatenation, and late score-averaging) gave a mean $\Delta c$ over the three seeds between −0.017 and +0.029 with every seed's interval including zero (Note S5).

##### *S14. Three limitations in detail.*

The main text states each of the following three limitations briefly. This note gives the detail. First, HANCOCK also provides an out-of-distribution split and a split that holds out oropharyngeal cancers, but evaluating both with paired $\Delta c$ would require more test events than this cohort has, so the estimates rest on the single in-distribution split. Second, the attention-based comparison of Note S6 was run on cancer-specific survival only, so results beyond these two pooling strategies are unknown, and a discrete-time survival objective may miss signal that a different likelihood would recover. Third, report fields vary between pathologists: for perineural invasion in oral cancer, the agreement ($\kappa$) was 0.38, where 1 is perfect agreement and 0 is chance agreement [16]. So an embedding could be more reproducible across centers, which one cohort cannot test.

##### ***S15. Endpoints, features, splits and seeds.***

*Endpoint construction.* Cancer-specific survival is counted from diagnosis. No patient died before surgery, so the days between diagnosis and surgery add time at risk but no events. HANCOCK records days from diagnosis to first treatment, a variable of the Clin+Path model, as 0 when the diagnosis was confirmed outside the center. This variable is 0 for 56 of the 763 patients. Without them, its median is 26 days (interquartile range, 17 to 38) instead of 25 (14 to 36). When we refitted the Clin+Path model, the staging-only model and the model with staging plus age and sex, counting survival from surgery, the Clin+Path model's mean concordance index in the 152 test patients was 0.779 and the staging-only model's 0.654. The Clin+Path model's mean $\Delta c$ was +0.125 over the staging-only model (95% CIs +0.010 to +0.268) and +0.132 over staging plus age and sex (+0.005 to +0.280), with 95% CIs above zero in all three seeds in both comparisons. Counted from diagnosis, the Clin+Path model without days from diagnosis to first treatment had a mean concordance index of 0.774, against 0.771 with this variable. Of the 213 deaths in HANCOCK, 115 are recorded as tumor-specific and 89 as explicitly non-tumor; the remaining 9 carry no recorded cause and are counted as events rather than censored, giving the 124 cancer-specific events (16%) used throughout, except for median follow-up, the competing-risks analysis of Note S3 and two of its three proportional-hazards models. HANCOCK's authors also counted deaths of unknown cause as events when they predicted survival status [17]. Three of the 9 are in the test set (3 of its 25 events). Censoring all 9 would leave 115 events instead of 124 (22 instead of 25 in the test set). Of the 22 patients not recorded as squamous cell carcinoma, 4 are in the test set, and none of these 4 had an event for either outcome. Reverse Kaplan–Meier median follow-up was 48.8 months for cancer-specific survival and 47.9 for recurrence, the latter against a median event time of 11.2 months. To compute median follow-up for cancer-specific survival, here and in Table S8, we counted only tumor-specific deaths as events and censored deaths of unknown cause. Counting the 9 deaths of unknown cause as events, as the main analyses do, gives 49.8 months in all 763 patients. We added time to recurrence in July 2026, after the cancer-specific analysis, as a second test of the hypothesis. We expected staging to predict recurrence less well than survival, which would leave WSI embeddings more room to add value. In five cohorts of laryngeal cancer, the area under the receiver operating characteristic curve (AUC) of TNM staging was 0.56 to 0.64 for local control and 0.57 to 0.70 for overall survival [8]. We censored deaths because recurrence-free survival, in which any death is an event, has 293 events in these 753 patients, and 118 of them are deaths without a recorded recurrence, so that outcome would partly repeat the survival analysis. It has 56 events in the 148 test patients, against 35 for time to recurrence. Our plan of July 2026 named it as a sensitivity analysis, and we did not run it with the linear models. Because deaths are censored, time to recurrence describes the rate of recurrence among patients still alive, not the absolute risk of recurrence. We did not run a competing-risks analysis for this outcome. Concordance indexes are computed over all follow-up, with no fixed time horizon. *Feature encoding.* Categorical fields retain an explicit level for missing or not-assessed values, so informative missingness enters as its own indicator rather than being imputed away; numeric fields were zero-filled and standardized. Standardization rescaled each feature to mean 0 and standard deviation 1. Whole-slide images are UNI embeddings [18] of 1,024 numbers per tile, mean-pooled into one vector per slide, separately for lymph-node (369 patients) and primary-tumor (701 patients) material. UNI is a vision transformer (ViT-L) that its authors pretrained without labels, with the self-supervised method DINOv2, on 100,130,900 tiles from 100,426 slides stained with hematoxylin and eosin, of 20 major tissue types [18]. Of these tiles, 75,832,905 were 256 by 256 pixels and 24,297,995 were 512 by 512 pixels, all at 20× magnification [18]. HANCOCK's download page (https://hancock.research.fau.eu/download) states that its tiles are 2,048 by 2,048 pixels, taken with a step of 2,048 pixels. HANCOCK's primary-tumor slides have 0.1213 µm per pixel and its lymph-node slides 0.1945 or 0.2634 µm per pixel, depending on the scanner [17], so a tile is 248 µm wide on a primary-tumor slide and 398 or 539 µm wide on a lymph-node slide. At 20× magnification a pixel is about 0.5 µm wide, so most of UNI's pretraining tiles were about 128 µm wide, and HANCOCK's tiles are two to four times wider. Eight of the 701 patients have two primary-tumor slides in HANCOCK (seven in the training set and one in the test set). For these eight patients, our code used the slide whose embedding file name does not end in “_a” and left out the other. *Splits and seeds.* Analyses use the HANCOCK default in-distribution split (611 training, 152 held-out test patients) as provided. HANCOCK's authors drew this split with a genetic algorithm that puts 20% of the patients in the test set and keeps the proportions of patients with a recurrence and of patients who died close to those of the whole cohort [17]. The three seeds (42, 7, 123) index repeated fits. In the main penalized Cox analyses each seed draws its own random 85% of the training set for fitting (the other 15% is not used, except as the validation set of Note S2) and, where the penalty is cross-validated, its own folds for choosing it. We kept the three seeds of our first analysis. Every seed is scored on the same test patients, and its 95% CIs come from a paired bootstrap of those patients. More seeds would add no test events and would not narrow the 95% CIs. They would show in more detail how a result changes with the training patients drawn. In the main analysis, both the Clin+Path model and the model with added features choose their penalty (0.1, 0.5, 1, 2 or 5) by fivefold cross-validation within the training set, taking the value with the highest mean concordance index over the five folds. The largest value was chosen in 9 of 15 fits of the model with added features and in 7 of 15 fits of the Clin+Path model, and in 7 of the 15 comparisons the two models chose different penalties (the five comparisons of Table S4, three seeds each). In that cross-validation, we standardized both models' features on the training part of each fold. We standardized each modality's features and computed their 16 principal components once, from the seed's 85% of the training set, and used the components in every fold. None of these steps used an outcome. The Clin+Path and staging-only models fitted in all patients use a fixed penalty of 1, so the larger model contains every feature of the smaller one and both are fitted the same way. The fixed penalty gives the concordance indexes of 0.771 and 0.720 and the staging-only comparison. The cross-validated penalty gives the WSI comparisons in Table 1 of the main text. We set the value of 1 when we first fitted all Clin+Path features (2 May 2026). A comment in an earlier script of ours records numerical instability at a penalty of 0.1 with about 140 features. This fit has 84 or 85. lifelines multiplies the penalty by the number of patients, so 1 is a strong penalty: a single standardized feature keeps about 14% of its unpenalized coefficient (our check on simulated data with 85 events in 520 patients). We used a penalty because the Clin+Path model has about 0.7 to 1.4 events per feature, depending on the outcome and the patients, far below the usual events-per-variable guidance [19, 20]. We reduced each embedding of 1,024 numbers to 16 principal components. In the training patients, the 16 components kept 64% of the variance of the standardized primary-tumor embeddings and 70% of the variance of the standardized lymph-node embeddings, for both outcomes and in every seed. We set the number 16 at our first diagnostic run (30 April 2026), recorded no reason, and did not vary it. With 53 to 106 events in the training patients with a slide, 16 components give 3.3 to 6.6 events per component. The neural networks (Notes S4–S6, S13) use one partition in every run, drawn with seed 42 (85% for fitting, 15% for early stopping), so there the seed changes only the randomness of training (starting weights, dropout, batch order). Some secondary analyses were run once: the Fine–Gray concordance comparison (Note S3) on seed 42's partition; the proportional-hazards checks (Notes S3, S10), the Fine–Gray hazard ratios (Note S3) and the univariate hazard ratio for the lymph-node ratio are single descriptive fits that include test-set patients. Bootstrap resamples come from fixed-seed generators, not from the seeds: most analyses advance one generator across the seeds, while the tissue-microarray contrast restarts it in every seed, so on a fixed set of patients it reuses the same resamples. The test set is fixed and never reseeded, and every scaler, principal component basis and model evaluated on the test set was fit on training-set patients only. *Cohort assignment by endpoint.* The comparison of each WSI modality uses all patients with that slide. Comparing models fitted on different cohorts would add the difference between the cohorts to the apparent gain. For cancer-specific survival, these are the 369 patients with a lymph-node slide and the 701 with a primary-tumor slide. For recurrence, they are the 362 patients with a lymph-node slide and the 692 with a primary-tumor slide among the 753 in the recurrence analysis. Blood biomarkers are compared for cancer-specific survival only, in all 763 patients. The WSI+tissue-microarray comparison uses the 323 patients with both slide types.

##### *S16. Whole-slide comparisons by nodal stage and in the 323 patients with both slide types.*

Each of the four WSI comparisons of Table 1 of the main text (primary-tumor and lymph-node WSI, for cancer-specific survival and for recurrence) was also evaluated separately in node-positive test patients and, for primary-tumor WSI, in node-negative test patients. The models were not refitted. As in Table 1, each model was fitted on the training patients with the slide, whatever their nodal stage. Only the test patients were divided, by the pN category of the pathology report, into node-negative (pN0), node-positive (pN1 to pN3b) and not assessed (NX). The NX test patients (28 with a primary-tumor slide, 2 with a lymph-node slide) are included in the rows for all test patients but were not analyzed as a separate group. Of the 369 patients with a lymph-node slide, one is node-negative, and that patient is in the training set, so lymph-node WSI could not be evaluated in node-negative test patients. Within each group, the $\Delta c$ and its 95% CI come from the paired bootstrap used for Table 1 (10,000 resamples per seed, stratified by event status), applied to that group's test patients. Both the main analysis and our first analysis (Note S12) were evaluated this way.

In Table S5, $\Delta c$ is the mean over the three seeds, and the range runs from the lowest lower bound to the highest upper bound of the three seeds' 95% CIs. The minimum detectable effect is the smallest $\Delta c$ detectable with 80% power for the row's events. We computed it for cancer-specific survival only (Note S9), and a dash means not computed. In the blocks for 701, 369, 692 and 362 patients, the rows for all test patients repeat Table 1 of the main text (main analysis) and Table S4 (first analysis). In Table S5, the columns “Seeds above / below 0” give the number of seeds whose 95% CI lies entirely above zero and the number whose interval lies entirely below zero. One interval, for cancer-specific survival and primary-tumor WSI in node-negative patients (main analysis, seed 123), has a lower bound of exactly 0.000 and is counted in neither. The node-negative comparisons rest on 5 cancer-specific events and 6 recurrences, too few to decide: for 5 events, the minimum detectable effect is 0.179. In the main analysis, no comparison by nodal stage had more than one seed's $\Delta c$ interval above zero. In our first analysis, primary-tumor WSI for cancer-specific survival in node-negative patients had two of three seeds' intervals above zero (mean $\Delta c$ $+0.083$, $-0.013$ to $+0.236$), which meets the criterion of Note S8, on 5 events.

Table S5 also gives the cancer-specific comparisons in the 323 patients with both a lymph-node and a primary-tumor slide (69 test patients, 13 events), with both models fitted on the training patients among these 323. Their intervals come from 500 resamples (Note S8). Until October 2026, the cancer-specific WSI comparisons of Table 1 used these patients (Note S8). These are also the patients of the WSI+tissue-microarray comparison (Note S13). Of these 323 patients, 319 are node-positive. In their test patients, the Clin+Path model's concordance index in our first analysis was 0.594 to 0.690 across the seeds, against 0.701 to 0.713 in the 73 test patients with a lymph-node slide and 0.742 to 0.755 in the 146 with a primary-tumor slide. Alone, lymph-node WSI had a concordance index of 0.693 to 0.720. In our first analysis, its $\Delta c$ was $+0.128$ ($-0.103$ to $+0.348$), above the minimum detectable effect for 13 events (0.111), and its mean $R^2$ was $+0.044$. Two seeds' intervals lay above zero, which meets the criterion of Note S8. The third seed's interval included zero. In the main analysis, its $\Delta c$ was $+0.043$ ($-0.009$ to $+0.134$) and its mean $R^2$ $+0.074$, and one seed's interval, seed 7's, lay above zero. Alone, primary-tumor WSI had a concordance index of 0.523 to 0.581. Its $\Delta c$ was $-0.026$ ($-0.239$ to $+0.145$) in our first analysis, where one seed's interval lay below zero, and $-0.007$ ($-0.063$ to $+0.041$) in the main analysis. Its mean $R^2$ was $-0.076$ and $-0.066$.

**Table S5** No WSI comparison met the criterion for added value in the main analysis, by nodal stage or in the 323 patients with both slide types. Abbreviations: $\Delta c$, change in concordance index of the model with the added modality; MDE, minimum detectable effect; pN0, node-negative; pN1 to pN3b, node-positive; Test / ev., test patients / events; WSI, whole-slide images.

| | | First analysis | | | Main analysis | | | |
|---|---|---|---|---|---|---|---|---|
| Nodal stage | Test / ev. | $\Delta c$ | Range | Seeds above / below 0 | $\Delta c$ | Range | Seeds above / below 0 | MDE |
| Cancer-specific survival, primary-tumor WSI (701 patients) | | | | | | | | |
| All | 146 / 24 | +0.038 | −0.041 to +0.125 | 0 / 0 | +0.015 | −0.009 to +0.041 | 1 / 0 | 0.082 |
| Node-negative | 45 / 5 | +0.083 | −0.013 to +0.236 | 2 / 0 | +0.010 | −0.083 to +0.092 | 0 / 0 | 0.179 |
| Node-positive | 73 / 16 | +0.050 | −0.064 to +0.178 | 0 / 0 | +0.017 | −0.019 to +0.061 | 0 / 0 | 0.100 |
| Cancer-specific survival, lymph-node WSI (369 patients) | | | | | | | | |
| All | 73 / 14 | +0.054 | −0.111 to +0.206 | 0 / 0 | +0.048 | −0.037 to +0.164 | 1 / 0 | 0.107 |
| Node-positive | 71 / 14 | +0.059 | −0.109 to +0.208 | 0 / 0 | +0.047 | −0.041 to +0.163 | 1 / 0 | 0.107 |
| Recurrence, primary-tumor WSI (692 patients) | | | | | | | | |
| All | 142 / 33 | −0.035 | −0.104 to +0.023 | 0 / 0 | +0.002 | −0.067 to +0.045 | 0 / 0 | — |
| Node-negative | 43 / 6 | −0.208 | −0.520 to +0.044 | 0 / 2 | −0.106 | −0.363 to +0.036 | 0 / 1 | — |
| Node-positive | 71 / 19 | −0.009 | −0.074 to +0.059 | 0 / 0 | +0.012 | −0.073 to +0.067 | 0 / 0 | — |
| Recurrence, lymph-node WSI (362 patients) | | | | | | | | |
| All | 71 / 17 | +0.036 | −0.074 to +0.158 | 0 / 0 | +0.010 | −0.016 to +0.043 | 0 / 0 | — |
| Node-positive | 69 / 17 | +0.040 | −0.060 to +0.159 | 0 / 0 | +0.010 | −0.016 to +0.044 | 0 / 0 | — |
| Cancer-specific survival, lymph-node WSI, 323 patients with both slide types | | | | | | | | |
| All | 69 / 13 | +0.128 | −0.103 to +0.348 | 2 / 0 | +0.043 | −0.009 to +0.134 | 1 / 0 | 0.111 |
| Cancer-specific survival, primary-tumor WSI, 323 patients with both slide types | | | | | | | | |
| All | 69 / 13 | −0.026 | −0.239 to +0.145 | 0 / 1 | −0.007 | −0.063 to +0.041 | 0 / 0 | 0.111 |

##### *S17. Recurrence analyses with the 10 patients whose first event precedes first treatment.*

Time to recurrence runs from first treatment. Ten of the 763 patients have their first recurrence, progression or metastasis recorded before their first treatment, so the recurrence analyses in the main text leave them out (753 patients, 175 events). Six of the 10 were recorded as metastatic at diagnosis. Here we kept them. The event was the first recurrence, progression or metastasis on or after the day of first treatment, and a patient with none was censored at the last follow-up. Four of the 10 had a later event and 6 were censored, which gives 763 patients and 179 events. With the same code and seeds, we repeated the Clin+Path model's concordance index and the recurrence comparisons for primary-tumor and lymph-node WSI, in the main analysis (Table 1 of the main text) and in our first analysis (Table S4). Each range below runs from the lowest lower bound to the highest upper bound of the three seeds' 95% CIs. The intervals with the 10 patients come from 500 resamples, and those without them from 10,000 (Note S8).

The Clin+Path model's concordance index was 0.733 with the 10 patients (152 test patients, 37 events) and 0.720 without them (148 test patients, 35 events). The test patients differ, so this is not a paired comparison. In our first analysis, the mean $\Delta c$ of primary-tumor WSI was $-0.030$ ($-0.087$ to $+0.027$) with the 10 patients and $-0.035$ ($-0.104$ to $+0.023$) without them (146 test patients with 35 events, and 142 with 33). The mean $\Delta c$ of lymph-node WSI was +0.027 (−0.103 to +0.147) with the 10 patients and +0.036 (−0.074 to +0.158) without them (73 test patients with 18 events, and 71 with 17). In the main analysis, the mean $\Delta c$ of primary-tumor WSI was −0.005 (−0.028 to +0.020) with the 10 patients and +0.002 (−0.067 to +0.045) without them, and that of lymph-node WSI was +0.009 (−0.017 to +0.045) with the 10 patients and +0.010 (−0.016 to +0.043) without them.

The mean $R^2$ of primary-tumor WSI was −0.034 with the 10 patients and −0.034 without them in our first analysis, and −0.035 and −0.031 in the main analysis. That of lymph-node WSI was +0.015 and +0.018 in our first analysis, and +0.066 and +0.080 in the main analysis. In the main analysis, the $R^2$ of lymph-node WSI was above 0.05 in every seed, with and without the 10 patients. In all of these comparisons, with and without the 10 patients, every seed's $\Delta c$ interval included zero. Keeping the 10 patients does not change the conclusions of the main text.

##### *S18. Models with the clinical variables alone and with the pathology-report fields alone.*

To divide the Clin+Path model's gain over the staging-only model between the clinical variables and the pathology-report fields, we fitted two more models for cancer-specific survival, post hoc. One had the 8 clinical variables of the Clin+Path model (17 encoded features), and the other its 17 pathology-report fields (84 encoded features, 83 in seed 123; Table S3). We fitted both with a fixed penalty of 1, in the same patients and seeds as the staging-only model, and compared models by $\Delta c$, with 10,000 paired bootstrap resamples and our criterion for added value (Note S8).

In the 152 test patients (25 events), the model with the clinical variables alone had concordance indexes of 0.661, 0.664 and 0.663 in seeds 42, 7 and 123 (mean 0.663), and the model with the pathology-report fields alone had 0.713, 0.727 and 0.739 (mean 0.726), against means of 0.771 for the Clin+Path model and 0.652 for the staging-only model. Adding the pathology-report fields to the clinical variables gave a mean $\Delta c$ of +0.108 (95% CIs −0.020 to +0.243). Adding the clinical variables to the pathology-report fields gave a mean $\Delta c$ of +0.044 (−0.017 to +0.130). Against the staging-only model, the model with the pathology-report fields alone had a mean $\Delta c$ of +0.075 (−0.043 to +0.220). In all three comparisons, every seed's 95% CI included zero, so none met our criterion for added value.

### Reporting checklist

This prognostic-modeling study is reported in accordance with the TRIPOD+AI statement for prediction models that use regression or machine learning [21]. Table S6 maps each checklist item to the manuscript section (or supplementary note) that addresses it; section-name locators are used in place of page numbers, which shift on journal typesetting. Items that do not apply to this single-cohort study are marked as such, with the reason. Items 3c and 14 are marked as not addressed.

**Table S6** TRIPOD+AI checklist for prediction-model studies, mapped to the sections of this manuscript and its Supplementary Information. Abbreviation: TRIPOD+AI, Transparent Reporting of a multivariable prediction model for Individual Prognosis Or Diagnosis, updated for artificial intelligence.

| Item | Checklist item | Reported in (section / Supplementary) |
| --- | --- | --- |
| *Title* | | |
| 1 | Identify the study as developing or evaluating a multivariable prediction model, the target population, and the outcome | Title; Abstract |
| *Abstract* | | |
| 2 | See TRIPOD+AI for Abstracts | Abstract |
| *Introduction* | | |
| 3a | Healthcare context and rationale, with reference to existing models | Introduction (paragraphs 1–2) |
| 3b | Target population, intended purpose in the care pathway and intended users | Introduction (paragraph 2: patients after primary surgery); Methods (Cohort and Endpoints: the models are applied after surgery). Intended users are not stated: the study tests added value and releases no model for use |
| 3c | Known health inequalities between sociodemographic groups | Not addressed: age and sex are variables of the model, but we give no result by sex or age group |
| 4 | Study objectives, including development or validation | Introduction (final paragraph); development and internal evaluation, no external validation |
| *Methods* | | |
| 5a | Sources of data, rationale and representativeness | Methods (Cohort and Endpoints); HANCOCK data descriptor; Discussion (Strengths and Limitations) |
| 5b | Dates of data, accrual and follow-up | HANCOCK data descriptor; Supplementary Note S15 (follow-up) |
| 6a | Setting, number and location of centers | Methods (Cohort and Endpoints: one center); HANCOCK data descriptor |
| 6b | Eligibility criteria | Methods (Cohort and Endpoints); Supplementary Table S8 |
| 6c | Treatments and how they were handled | Supplementary Tables S3, S8 |
| 7 | Data pre-processing and quality checks, including across sociodemographic groups | Methods (Model Inputs); Supplementary Notes S7, S15. Not examined across sociodemographic groups |
| 8a | Outcome and time horizon, how and when assessed, rationale, consistency across groups | Methods (Cohort and Endpoints); Supplementary Note S15 (why time to recurrence; no fixed time horizon). Not examined across sociodemographic groups |
| 8b | Outcome assessors, if subjective | Not applicable: records-based endpoints in a retrospective secondary analysis |
| 8c | Blinding of outcome assessment | Not applicable: records-based endpoints in a retrospective secondary analysis |
| 9a | Choice of initial predictors and pre-selection | Methods (Model Inputs: routine clinical variables and all 17 pathology-report fields that HANCOCK records, no selection); Supplementary Note S7 |
| 9b | Definition of predictors, how and when measured, blinding | Methods (Model Inputs); Supplementary Table S3; predictors are report fields recorded before outcome ascertainment |

**Table S6** (continued)

| Item | Checklist item | Reported in (section / Supplementary) |
| --- | --- | --- |
| 9c | Predictor assessors, if subjective | Not reported in this study; see the HANCOCK data descriptor |
| 10 | How the study size was arrived at and justified | Methods (Cohort and Endpoints; Statistical Power); Supplementary Note S9 (computed after the analysis) |
| 11 | Missing data and reasons for omitting data | Supplementary Notes S7, S15 (categorical not-assessed values as explicit indicator levels, not imputed; numeric fields zero-filled); Supplementary Table S8 (values not assessed); Supplementary Table S3; Methods (Cohort and Endpoints: the 10 patients); Supplementary Note S17 |
| 12a | How data were used and partitioned | Methods (Model Inputs: default split, three seeds); Supplementary Note S15 |
| 12b | How predictors were handled | Supplementary Notes S7, S15; Supplementary Table S3 |
| 12c | Type of model, rationale, building steps, tuning, internal validation | Methods (Survival Model; Criterion for Added Prognostic Value); Supplementary Notes S4, S12, S15 |
| 12d | Heterogeneity across clusters | Not applicable: one center |
| 12e | Performance measures and plots, comparison of models | Methods (Criterion for Added Prognostic Value); Figure 1 of the main text; Supplementary Notes S8, S10. Supplementary Note S10 gives the integrated Brier score; calibration was not assessed (Discussion, Strengths and Limitations) |
| 12f | Model updating | Not applicable: no model was updated |
| 12g | How predictions were calculated for evaluation | Not applicable: no external evaluation of an existing model |
| 13 | Class imbalance | Not applicable: none used |
| 14 | Fairness | Not addressed: age and sex are variables of the model, but we give no result by sex or age group |
| 15 | Model output and thresholds | Methods (Survival Model: a continuous risk score, evaluated by the concordance index); no classification or risk groups |
| 16 | Differences between development and evaluation data | Methods (Model Inputs: same cohort, HANCOCK’s default split) |
| 17 | Ethical approval | Methods (Ethics) |
| *Open science* | | |
| 18a | Funding | Support |
| 18b | Conflicts of interest | Authors’ disclosures of potential conflicts of interest |
| 18c | Protocol | Supplementary Note S8: no protocol was prepared |
| 18d | Registration | Supplementary Note S8: not registered |
| 18e | Data | Data sharing statement |
| 18f | Code | Data sharing statement |
| *Patient and public involvement* | | |
| 19 | Patient and public involvement | Stated here: no patient or public involvement. The study is a secondary analysis of a public dataset (Methods, Ethics) |
| *Results* | | |
| 20a | Flow, outcome numbers, follow-up | Methods (Cohort and Endpoints); Supplementary Table S8; Supplementary Note S15 |

**Table S6** (continued)

| Item | Checklist item | Reported in (section / Supplementary) |
| --- | --- | --- |
| 20b | Characteristics | Supplementary Tables S3, S8 |
| 20c | Comparison with development data | Not applicable: no external evaluation |
| 21 | Participants and events in each analysis | Methods (Cohort and Endpoints); Table 1 of the main text; Supplementary Table S8; Supplementary Note S15 |
| 22 | Full model to allow individual predictions | Methods (Survival Model: specification); Supplementary Note S7 and Table S3 (encoded inputs). Full coefficients are not released: the study evaluates incremental discrimination rather than a deployable score; reproduction code is described in the Data sharing statement |
| 23a | Performance with confidence intervals, key subgroups | Results; Table 1 and Figure 1 of the main text; Supplementary Notes S10, S16 |
| 23b | Heterogeneity across clusters | Not applicable: one center |
| 24 | Model updating | Not applicable: no model was updated |
| *Discussion* | | |
| 25 | Overall interpretation | Discussion (opening paragraphs) |
| 26 | Limitations | Discussion (Strengths and Limitations) |
| 27a | Poor quality or unavailable input data | Not applicable: no model for use |
| 27b | User interaction and expertise | Not applicable: no model for use |
| 27c | Next steps | Discussion (Clinical Use and Next Steps) |

### Published models of whole-slide images in head and neck cancer

Table S7 lists the published head and neck models that the Introduction and the Discussion of the main text cite. It is a selection, not a systematic review. We searched PubMed on 2 November 2026 for studies of whole-slide images and prognosis in head and neck cancer, assessed 19 head and neck or pan-cancer studies, and kept the 14 whose abstract or main text reported clinical variables beside the images. We did not read their supplementary files. The table leaves out studies that we assess in a separate survey. Thirteen studies compared WSI features with clinical variables or adjusted for them; the other, on HANCOCK, did not combine the two. None of the 14 named extranodal extension in its main text. One tested perineural and lymphovascular invasion as clinical variables, one used them as features without slides, and one compared perineural invasion between risk groups. Margins appeared in two main texts: as a matching variable in one and as a description of the cohort in the other. Six studies measured the change when images were added to clinical variables; seven adjusted for clinical variables or compared them side by side. In test or validation patients, the clinical models of five studies had concordance indexes of 0.54 to 0.721. Another study gave a concordance index of 0.65 for an HPV test alone. Two studies named a paired method for the difference, and one used a t test.

**Table S7** In 14 published studies of whole-slide images in head and neck cancer, no main text named extranodal extension. Abbreviations: AUC, area under the receiver operating characteristic curve; $c$, concordance index; CI, confidence interval; CT, computed tomography; HNSCC, head and neck squamous cell carcinoma; HPV, human papillomavirus; MRI, magnetic resonance imaging; PD-L1, programmed death-ligand 1; TCGA, The Cancer Genome Atlas; TMA, tissue microarray; TNM, tumor, node, metastasis; WSI, whole-slide images.

| Study | Patients and outcome | Inputs besides slides | Clinical variables | $c$ or AUC, without and with images (95% CI) | Test of the difference |
|---|---|---|---|---|---|
| Cheerla 2019 [22] | TCGA, 20 cancers, results for head and neck cancer; overall survival | MicroRNA, mRNA | Race, age, gender, grade | Trained with multimodal dropout: $c$ 0.64, 0.65 (with microRNA); 0.66, 0.67 (with microRNA and mRNA). Trained without it: 0.64, 0.61; 0.63, 0.61 | None reported |
| Zhang 2020 [23] | Nasopharyngeal, 220 (132 training, 44 internal test, 44 external test); failure-free survival | MRI | Sex, N stage, tumor-infiltrating lymphocyte grade | $c$ 0.602, 0.828 (internal test); 0.679, 0.834 (external test) | Student t test |
| Chen 2021 [24] | HNSCC: TCGA 212 (149 training, 63 test), TMA cohort 126; overall survival | Gene expression | Adjusted for age, TNM stage, grade, transcriptional subtype | No $c$ for a model without images; a clinical model appears only in a decision-curve analysis. With images: $c$ 0.768 (0.715 to 0.820), training; adjusted hazard ratio 5.17 (2.82 to 9.41) | None reported |
| Klein 2023 [25] | Oropharyngeal, 906; overall survival | None | Adjusted for therapy, tumor size, nodal status, smoking history, sex; HPV test compared side by side | $c$ 0.65 (HPV test), 0.71 (image score); no $c$ for a model with both | None reported |
| Adachi 2024 [26] | cT1-2N0 tongue, 148 (109 training, 39 test with 7 recurrences); lymph-node recurrence | None | pT, depth of invasion (also tried: lymphatic, vascular and perineural invasion, age, sex, side) | AUC 0.835, 0.991 (test) | None reported |
| Hou 2024 [27] | Nasopharyngeal, 357 (250 training, 107 validation); progression-free survival | MRI | T, N, family history, lactate dehydrogenase | $c$ 0.576 (0.484 to 0.667; the paper's text gives 0.484 to 0.627), 0.785 (0.716 to 0.875) (validation) | compareC, $P<0.001$ |
| Cai 2025 [28] | HNSCC, test sets of 42 and 365 (TCGA); cancer-specific survival | None | Adjusted for T, N, M (also tested: age, sex, race, stage, site, grade, alcohol, smoking) | No model without images. With images: AUC 0.739, 0.705, 0.691 at 1, 3, 5 years; adjusted hazard ratio 10.265 (2.445 to 43.093) | None reported |
| Cai 2025 [29] | Oral, 240 (122 training, 52 validation, 66 external test); overall survival | None | Stage, grade (selected from sex, age, site, tobacco, alcohol, T, N, stage, grade, blood values) | $c$ 0.721, 0.817 (validation) | None reported |

**Table S7** (continued)

| Study | Patients and outcome | Inputs besides slides | Clinical variables | $c$ or AUC, without and with images (95% CI) | Test of the difference |
| --- | --- | --- | --- | --- | --- |
| Dörrich 2025 [17] | HANCOCK, 763; survival and recurrence status | Blood, diagnosis codes, TMA cell densities | Clinical and pathology features, including lymphatic, vascular and perineural invasion; slides not combined with them | AUC up to 0.79 (no slides); 0.65 (WSI), 0.69 (WSI and TMA) for survival status | None reported |
| Shao 2025 [30] | Oral, TCGA 257; overall survival | None | Tumor stage, age in the nomogram (also tested: T, N, M, gender, alcohol, smoking) | No model without images. With images: AUC 0.71, 0.73, 0.69 at 1, 3, 5 years | None reported |
| Song 2025 [31] | HPV-associated oropharyngeal, 277 (120 training, 52 validation, 105 test); disease-free survival | CT | Adjusted for T, N, smoking pack-years, age, sex, treatment | Test: $c$ 0.57 (clinical variables), 0.79 (images; 0.81 in the abstract); adding the clinical model to the image model did not improve the prediction; adjusted hazard ratio 17 (4.9 to 58) | None reported |
| Belete 2026 [32] | Recurrent or metastatic HNSCC on pembrolizumab, 230 (157 with slides; test groups of 22 and 27); progression-free survival | Gene expression | Age, PD-L1 score, gender, biopsy site, HPV, side by side | Two test groups: $c$ 0.54, 0.61 (clinical); 0.78, 0.57 (images); 0.86, 0.81 (images and gene expression); no model of clinical variables and images | None reported |
| Chen 2026 [33] | 24 cancers, 8,856 cases; comparison with stage pooled over cancers; disease-free survival | None | Stage, age | AUC 0.691 (stage), 0.781 (0.770 to 0.791) (stage, age and image score), training | DeLong, $P<0.0001$ |
| Zhao 2026 [34] | HNSCC: TCGA 449, HANCOCK 701; progression-free interval or survival | None; gene expression predicted from slides | Adjusted in TCGA for age, sex, stage, nodal status, radiotherapy; matched on T, N, margin, radiotherapy | No $c$ comparison. TCGA adjusted hazard ratio 4.863 (2.896 to 8.164); HANCOCK hazard ratio 1.40 (1.03 to 1.90) for the high-risk group, 1.001 (0.999 to 1.003) for the continuous score | None reported |

### Patient characteristics

**Table S8** Almost all patients with a lymph-node slide were node-positive, whereas patients with a primary-tumor slide resembled all 763 patients. Abbreviations: HPV, human papillomavirus; IQR, interquartile range.

| Characteristic | All patients (n=763) | Primary-tumor slide (n=701) | Lymph-node slide (n=369) |
| --- | --- | --- | --- |
| Age, median (IQR), years | 61 (54 to 69) | 61 (54 to 69) | 59 (54 to 66) |
| Male | 614 (80%) | 559 (80%) | 300 (81%) |
| Female | 149 (20%) | 142 (20%) | 69 (19%) |

**Table S8** (continued)

| Characteristic | All patients (n=763) | Primary-tumor slide (n=701) | Lymph-node slide (n=369) |
|---|---|---|---|
| **Primary tumor site** | | | |
| Oropharynx | 331 (43%) | 312 (45%) | 208 (56%) |
| Larynx | 207 (27%) | 180 (26%) | 55 (15%) |
| Oral cavity | 134 (18%) | 129 (18%) | 43 (12%) |
| Hypopharynx | 89 (12%) | 79 (11%) | 61 (17%) |
| Unknown primary | 2 (<1%) | 1 (<1%) | 2 (1%) |
| **T category** | | | |
| pT1 or pT2 | 539 (71%) | 510 (73%) | 234 (63%) |
| pT3 or pT4 | 219 (29%) | 187 (27%) | 132 (36%) |
| Carcinoma in situ (pTis) | 1 (<1%) | 1 (<1%) | 0 (0%) |
| T not assessed (TX) | 4 (1%) | 3 (<1%) | 3 (1%) |
| **N category** | | | |
| Node-negative (pN0) | 200 (26%) | 189 (27%) | 1 (<1%) |
| Node-positive (pN1 to pN3b) | 411 (54%) | 363 (52%) | 365 (99%) |
| Nodes not assessed (NX) | 152 (20%) | 149 (21%) | 3 (1%) |
| **Extranodal extension** | | | |
| Present | 201 (26%) | 171 (24%) | 185 (50%) |
| Absent | 197 (26%) | 180 (26%) | 172 (47%) |
| Not recorded, node-negative or nodes not assessed | 349 (46%) | 335 (48%) | 3 (1%) |
| Not recorded, node-positive | 16 (2%) | 15 (2%) | 9 (2%) |
| **Other pathology-report fields** | | | |
| Lymphovascular invasion present | 142 (19%) | 122 (17%) | 111 (30%) |
| Perineural invasion present | 135 (18%) | 122 (17%) | 86 (23%) |
| Clear margin (R0) | 685 (90%) | 628 (90%) | 321 (87%) |
| Positive margin (R1 or R2) | 53 (7%) | 50 (7%) | 38 (10%) |
| Margin not assessed (RX) | 25 (3%) | 23 (3%) | 10 (3%) |
| Grade 1 or 2 | 252 (33%) | 240 (34%) | 68 (18%) |
| Grade 3 | 370 (48%) | 330 (47%) | 197 (53%) |
| Not graded (HPV/p16 positive) | 141 (18%) | 131 (19%) | 104 (28%) |
| **HPV/p16 status** | | | |
| Positive | 141 (18%) | 131 (19%) | 104 (28%) |
| Negative | 191 (25%) | 181 (26%) | 106 (29%) |
| Not tested | 431 (56%) | 389 (55%) | 159 (43%) |
| **Adjuvant treatment** | | | |
| None (surgery only) | 283 (37%) | 269 (38%) | 72 (20%) |
| Radiotherapy | 168 (22%) | 159 (23%) | 71 (19%) |
| Chemoradiotherapy | 309 (40%) | 270 (39%) | 223 (60%) |
| Other or not recorded | 3 (<1%) | 3 (<1%) | 3 (1%) |
| **Outcomes** | | | |
| Cancer-specific survival events | 124 (16%) | 110 (16%) | 79 (21%) |
| Of which deaths of unknown cause | 9 | 8 | 4 |
| Recurrences, of patients analyzed | 175 of 753 (23%) | 157 of 692 (23%) | 99 of 362 (27%) |
| Median follow-up, cancer-specific survival, months | 48.8 | 49.1 | 54.8 |
| Median follow-up, recurrence, months | 47.9 | 48.2 | 54.0 |
| **Data split** | | | |
| Training patients | 611 (80%) | 555 (79%) | 296 (80%) |
| Test patients | 152 (20%) | 146 (21%) | 73 (20%) |

### References


[1] Fine JP, Gray RJ. A proportional hazards model for the subdistribution of a competing risk. Journal of the American Statistical Association. 1999;94(446):496–509. https://doi.org/10.1080/01621459.1999.10474144.

[2] Gensheimer MF, Narasimhan B. A scalable discrete-time survival model for neural networks. PeerJ. 2019;7:e6257. https://doi.org/10.7717/peerj.6257.

[3] Christodoulou E, Ma J, Collins GS, Steyerberg EW, Verbakel JY, Van Calster B. A systematic review shows no performance benefit of machine learning over logistic regression for clinical prediction models. Journal of Clinical Epidemiology. 2019;110:12–22. https://doi.org/10.1016/j.jclinepi.2019.02.004.

[4] Ilse M, Tomczak JM, Welling M. Attention-based deep multiple instance learning. In: Proceedings of the 35th International Conference on Machine Learning (ICML). Vol 80. Proceedings of machine learning research.; 2018:2127–2136. https://proceedings.mlr.press/v80/ilse18a.html

[5] Brierley JD, Gospodarowicz MK, Wittekind C, eds. TNM Classification of Malignant Tumours. 8th ed. Wiley-Blackwell; 2017.

[6] Amin MB, Edge SB, Greene FL, et al. AJCC Cancer Staging Manual. 8th ed. Springer; 2017.

[7] Therneau TM, Grambsch PM, Fleming TR. Martingale-based residuals for survival models. Biometrika. 1990;77(1):147–160. https://doi.org/10.1093/biomet/77.1.147.

[8] Abou-Foul AK, Dretzke J, Albon E, et al. Clinical predictive models for recurrence and survival in treated laryngeal and hypopharyngeal cancer: A systematic review and meta-analysis. Frontiers in Oncology. 2024;14:1478385. https://doi.org/10.3389/fonc.2024.1478385.

[9] Vickers AJ, Cronin AM, Begg CB. One statistical test is sufficient for assessing new predictive markers. BMC Medical Research Methodology. 2011;11:13. https://doi.org/10.1186/1471-2288-11-13.

[10] Cook NR. Use and misuse of the receiver operating characteristic curve in risk prediction. Circulation. 2007;115(7):928–935. https://doi.org/10.1161/CIRCULATIONAHA.106.672402.

[11] Grambsch PM, Therneau TM. Proportional hazards tests and diagnostics based on weighted residuals. Biometrika. 1994;81(3):515–526. https://doi.org/10.1093/biomet/81.3.515.

[12] Ho AS, Kim S, Tighiouart M, et al. Metastatic lymph node burden and survival in oral cavity cancer. Journal of Clinical Oncology. 2017;35(31):3601–3609. https://doi.org/10.1200/JCO.2016.71.1176.

[13] Patel SG, Amit M, Yen TC, et al. Lymph node density in oral cavity cancer: Results of the International Consortium for Outcomes Research. British Journal of Cancer. 2013;109(8):2087–2095. https://doi.org/10.1038/bjc.2013.570.

[14] Graf E, Schmoor C, Sauerbrei W, Schumacher M. Assessment and comparison of prognostic classification schemes for survival data. Statistics in Medicine. 1999;18(17–18):2529–2545. https://doi.org/10.1002/(SICI)1097-0258(19990915/30)18:17/18⟨2529::AID-SIM274⟩3.0.CO;2-5.

[15] Ang KK, Harris J, Wheeler R, et al. Human papillomavirus and survival of patients with oropharyngeal cancer. New England Journal of Medicine. 2010;363(1):24–35. https://doi.org/10.1056/NEJMoa0912217.

[16] Chi AC, Katabi N, Chen HS, Cheng YSL. Interobserver variation among pathologists in evaluating perineural invasion for oral squamous cell carcinoma. Head and Neck Pathology. 2016;10(4):451–464. https://doi.org/10.1007/s12105-016-0722-9.

[17] Dörrich M, Balk M, Heusinger T, et al. A multimodal dataset for precision oncology in head and neck cancer. Nature Communications. 2025;16:7163. https://doi.org/10.1038/s41467-025-62386-6.

[18] Chen RJ, Ding T, Lu MY, et al. Towards a general-purpose foundation model for computational pathology. Nature Medicine. 2024;30(3):850–862. https://doi.org/10.1038/s41591-024-02857-3.

[19] Peduzzi P, Concato J, Kemper E, Holford TR, Feinstein AR. A simulation study of the number of events per variable in logistic regression analysis. Journal of Clinical Epidemiology. 1996;49(12):1373–1379. https://doi.org/10.1016/S0895-4356(96)00236-3.

[20] Riley RD, Snell KIE, Ensor J, et al. Minimum sample size for developing a multivariable prediction model: PART II — binary and time-to-event outcomes. Statistics in Medicine. 2019;38(7):1276–1296. https://doi.org/10.1002/sim.7992.

[21] Collins GS, Moons KGM, Dhiman P, et al. TRIPOD+AI statement: Updated guidance for reporting clinical prediction models that use regression or machine learning methods. BMJ. 2024;385:e078378. https://doi.org/10.1136/bmj-2023-078378.

[22] Cheerla A, Gevaert O. Deep learning with multimodal representation for pancancer prognosis prediction. Bioinformatics. 2019;35(14):i446–i454. https://doi.org/10.1093/bioinformatics/btz342.

[23] Zhang F, Zhong LZ, Zhao X, et al. A deep-learning-based prognostic nomogram integrating microscopic digital pathology and macroscopic magnetic resonance images in nasopharyngeal carcinoma: A multi-cohort study. Therapeutic Advances in Medical Oncology. 2020;12:1758835920971416. https://doi.org/10.1177/1758835920971416.

[24] Chen L, Zeng H, Zhang M, Luo Y, Ma X. Histopathological image and gene expression pattern analysis for predicting molecular features and prognosis of head and neck squamous cell carcinoma. Cancer Medicine. 2021;10(13):4615–4628. https://doi.org/10.1002/cam4.3965.

[25] Klein S, Wuerdemann N, Demers I, et al. Predicting HPV association using deep learning and regular H&E stains allows granular stratification of oropharyngeal cancer patients. npj Digital Medicine. 2023;6(1):152. https://doi.org/10.1038/s41746-023-00901-z.

[26] Adachi M, Taki T, Kojima M, et al. Predicting lymph node recurrence in cT1-2N0 tongue squamous cell carcinoma: Collaboration between artificial intelligence and pathologists. Journal of Pathology: Clinical Research. 2024;10(5):e12392. https://doi.org/10.1002/2056-4538.12392.

[27] Hou J, Yi X, Li H, et al. Integrative radiopathomics model for predicting progression-free survival in patients with nonmetastatic nasopharyngeal carcinoma. Journal of Cancer Research and Clinical Oncology. 2024;150(9):415. https://doi.org/10.1007/s00432-024-05930-z.

[28] Cai XJ, Peng CR, Cui YY, et al. Identification of genomic alteration and prognosis using pathomics-based artificial intelligence in oral leukoplakia and head and neck squamous cell carcinoma: A multicenter experimental study. International Journal of Surgery. 2025;111(1):426–438. https://doi.org/10.1097/JS9.0000000000002077.

[29] Cai XJ, Peng CR, Ding CY, et al. Tumor cell- and infiltrating immune cell-based supervised learning artificial intelligence multimodal platform for tumor prognosis. npj Precision Oncology. 2025;9(1):348. https://doi.org/10.1038/s41698-025-01125-y.

[30] Shao T, Ni P, Wang C, Li J, Lv X. Prediction of pathological grade of oral squamous cell carcinoma and construction of prognostic model based on deep learning algorithm. Discover Oncology. 2025;16(1):976. https://doi.org/10.1007/s12672-025-02144-8.

[31] Song B, Leroy A, Yang K, et al. Deep learning informed multimodal fusion of radiology and pathology to predict outcomes in HPV-associated oropharyngeal squamous cell carcinoma. eBioMedicine. 2025;114:105663. https://doi.org/10.1016/j.ebiom.2025.105663.

[32] Belete M, Thakkar N, Khatri I, et al. Integrated histopathology–transcriptomic biomarker enhances survival prediction in HNSCC patients treated with immunotherapy. Translational Oncology. 2026;70:102822. https://doi.org/10.1016/j.tranon.2026.102822.

[33] Chen S, Zhang E, Sun F, et al. Deep learning-based multi-cancer analysis for predicting disease-free survival across multiple cancer types. Cancers. 2026;18(18):2948. https://doi.org/10.3390/cancers18182948.

[34] Zhao D, Huang Z, Xu J, Zhang Z, Hess J, Feng B. MGP_HNSC32: A H&E morphology-derived 32-gene prognostic signature in head and neck squamous cell carcinoma. Cancer Medicine. 2026;15(11):e72427. https://doi.org/10.1002/cam4.72427.
